# Large language model priors guide patient selection and phase III trial decisions

**DOI:** 10.64898/2026.12.17.26370786

**Authors:** Chong Wu, Jie Xu, Lifeng Lin, Yichi Zhang, Xiling Shen, Jianjun Zhang, Ying Yuan, Scott Kopetz

## Abstract

About 40% to 50% of phase III trials fail, often because broad enrollment dilutes benefit in a biological subset. Uncalibrated biology can miss human resistance, whereas data-driven causal machine learning overfits small phase II cohorts. Here we present PRIMER, which uses large language models to read an outcome-blinded protocol, check pathway hypotheses on reference tissue without trial data (PRIMER-Ref), or calibrate them with phase II data (PRIMER-IPD). Bayesian trial design then recommends stopping, enrolling biomarker-positive patients, or testing all patients and biomarker-positive patients together via graphical co-primary testing. In a 13-program resampling benchmark, confirmatory success among advanced candidates rose from 28.0% for standard gating and 27.9% for causal machine learning to 39.9% with PRIMER-Ref and 39.2% with PRIMER-IPD. Across 108 phase III trials completed after model training, primary endpoint success separated from 86.6% for co-primary recommendations to 46.7% for enrichment and 18.2% for futility risk. We also locked predictions for 207 ongoing phase III trials.

## Introduction

About 40% to 50% of investigational drugs and biologics that show encouraging activity in phase II fail to improve clinical outcomes in confirmatory phase III randomized trials^1–3^. A recurring clinical cause is responder dilution^4,5^. Broad intention-to-treat enrollment averages patients whose disease depends on the targeted pathway with patients driven by parallel escape pathways or already controlled by active standard of care. In untreated metastatic renal cell carcinoma (IMmotion150), for example, comparison against standard-of-care sunitinib masked overall response to programmed death-ligand 1 blockade, even though patients with T cell-inflamed, low-angiogenesis tumors derived substantial benefit^6^.

Pre-treatment tumor biopsies, mucosal samples, and blood profiles offer a route to select likely responders before phase III commitment, yet finding who gains more from treatment than control is far harder than predicting prognosis. Because a treatment-by-biomarker interaction compares treatment effects between biomarker-positive and biomarker-negative subgroups, detecting it requires roughly four times the sample size needed to detect an overall treatment effect of the same magnitude^7,8^. When data-driven causal machine learning methods^9–11^ search across thousands of transcripts in typical phase II cohorts of 30 to 250 patients, cohort noise overwhelms biological signal and yields unstable subgroup rules that fail to replicate in phase III^4,7,12^.

Decades of experimental pharmacology, receptor signaling studies, and human genetics^13^ already constrain which cellular pathways sensitize diseased tissue to a drug and which pathways favor the comparator regimen. Large language models (LLMs) trained across biomedical literature^14,15^ can synthesize this mechanistic knowledge directly from an outcome-blinded trial protocol, acting like a systematic clinician-scientist who commits to a testable pathway hypothesis before patient outcomes are unmasked^16,17^. Biological hypotheses alone, however, can miss unexpected human resistance, and restricting phase III enrollment trades a larger responder effect against a smaller eligible patient population^4,5^. Rather than treating biological knowledge and statistical learning as competing alternatives, anchoring statistical estimation to a locked mechanistic hypothesis lets small randomized cohorts stabilize responder discovery while allowing clinical trial data to confirm, refine, or overrule the initial biology.

Here we present PRIMER (Prospective Responder Inference and Molecular Enrichment for Randomized trials), a clinical trial design framework that connects blinded protocol reasoning to phase III patient selection and advancement decisions through two parallel workflows (Fig. 1). PRIMER without trial data (PRIMER-Ref) checks protocol-derived pathway hypotheses on independent human reference tissue inside a privacy-preserving local sandbox^18^ to lock biopsy responder scores and companion diagnostic cutoffs before trial molecular data exist. PRIMER with phase II data (PRIMER-IPD) evaluates the protocol-derived pathway score on phase II baseline biopsies as a cohort-standardized prior anchor and fits residual pathway weights on randomized outcomes^9,11^, shrinking toward that prior in small cohorts while overriding discordant hypotheses. Both workflows then estimate the Bayesian predictive probability of success (PPoS, the predicted probability that a phase III trial will meet its primary endpoint)^19^. Comparing PPoS guides whether to stop for futility, enroll biomarker-positive patients, or test all patients and biomarker-positive patients together via graphical co-primary testing while holding overall false positive error (one-sided family-wise error rate [FWER]) below 2.5%^20,21^. Across 38 randomized phase II comparisons (3,025 unique participants, 11 diseases) and 22 completed phase III molecular comparisons (5,341 unique participants across 18 trials), PRIMER outperformed causal machine learning, replicated across six language models, and stratified phase III survival without fitting to phase III outcomes. In a 13-program resampling benchmark, confirmatory success among advanced candidates rose from 28.0% for standard gating and 27.9% for causal machine learning to 39.9% with PRIMER-Ref and 39.2% with PRIMER-IPD. Across 108 phase III trials completed after the June 2026 training knowledge cutoff of the primary LLM (*N* = 79,693, adjudicated on registered primary endpoints^22^), primary endpoint success separated from 86.6% for PRIMER-Ref co-primary recommendations to 46.7% for enrichment and 18.2% for futility risk. We also locked prospective predictions for 207 ongoing phase III trials (*N* = 225,329) with primary readouts expected through 2028.

**Figure 1.**
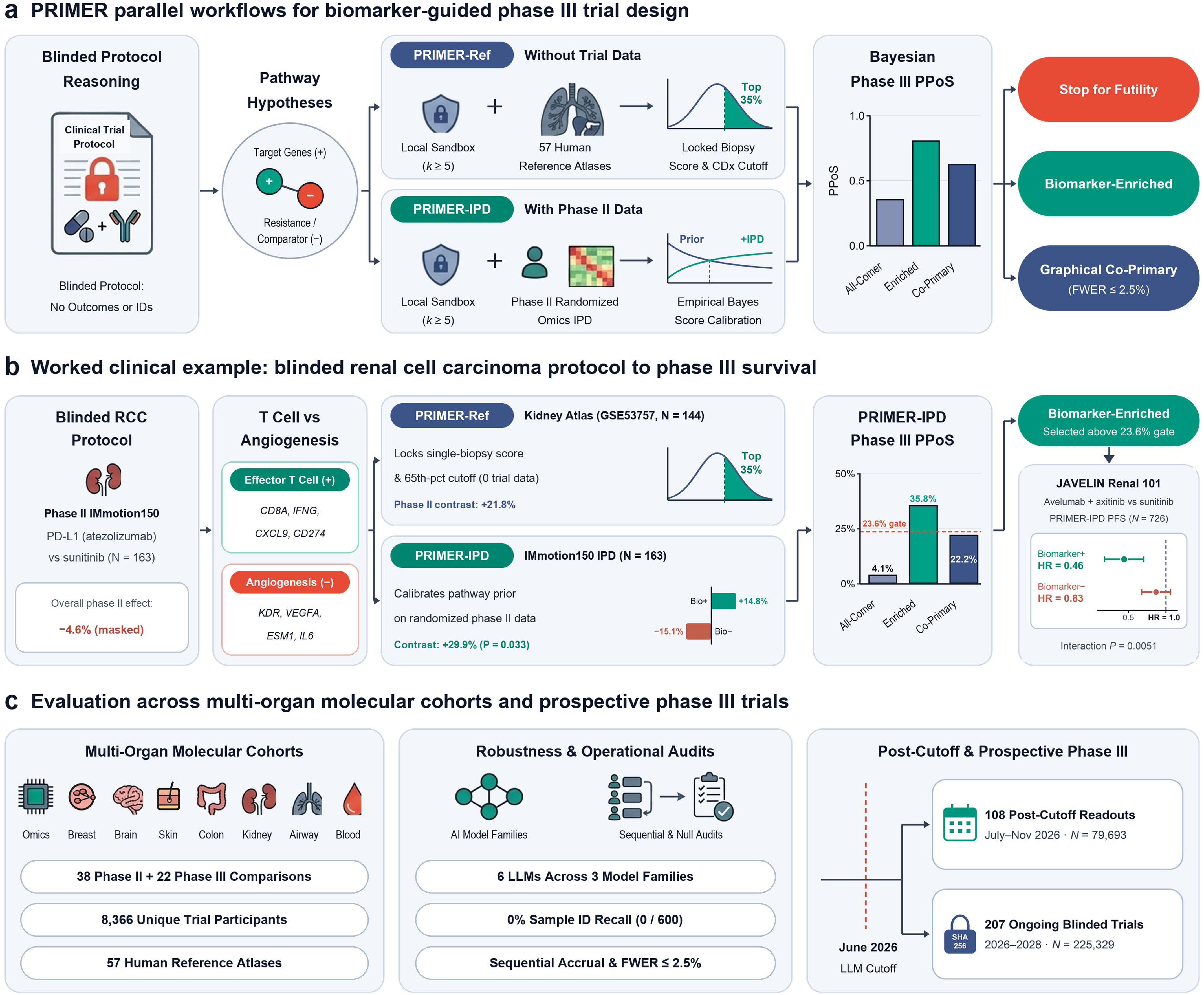
PRIMER workflows, worked clinical example, and clinical trial evaluation. **a**, Blinded protocol reasoning, parallel calibration tracks, and phase III trial routing. Before clinical outcomes or treatment assignments are unmasked, an LLM reads an outcome-blinded protocol and proposes positive target dependency genes (+) versus negative resistance or comparator genes (−). Inside a privacy-preserving local sandbox enforcing *k* ≥ 5 sample aggregation (zero patient records exposed), PRIMER without trial data (PRIMER-Ref, top track) locks single-biopsy responder scores and CDx cutoffs on human reference tissue (57 curated atlases or a user cohort). PRIMER with phase II data (PRIMER-IPD, bottom track) calibrates the protocol-derived pathway prior on randomized phase II molecular and outcome data. Both tracks compute Bayesian phase III PPoS to recommend futility stopping, biomarker-enriched enrollment, or graphical co-primary testing of all patients and biomarker-positive patients (one-sided FWER ≤ 2.5%). **b**, Worked clinical example on blinded phase II renal cell carcinoma (IMmotion150 atezolizumab versus sunitinib, *N* = 163, unstratified response −4.6%). T cell versus angiogenesis scoring (+21.8% in PRIMER-Ref; +29.9% in PRIMER-IPD, *P* = 0.033) selected the regimen above the 23.6% gate for biomarker-enriched phase III (PRIMER-IPD PPoS 35.8% versus 4.1% all-comer). Transferred to phase III JAVELIN Renal 101 (avelumab plus axitinib versus sunitinib, *N* = 726), locked PRIMER-IPD scoring stratified PFS (HR = 0.46 versus 0.83, interaction *P* = 0.0051). **c**, Evaluation across 38 phase II and 22 phase III molecular comparisons (8,366 unique participants and 57 reference atlases), multi-LLM and sequential accrual audits, 108 post-cutoff 2026 phase III readouts (*N* = 79,693), and 207 ongoing blinded phase III trials (*N* = 225,329, 2026–2028).

## Results

### PRIMER links blinded protocol reasoning to phase III trial decisions

Choosing whether to advance a drug into phase III and which patients to enroll requires committing to a biological responder hypothesis before clinical trial outcomes are unmasked^16,17^. PRIMER begins by having an LLM (i.e., Claude Fable 5.2, June 2026 training knowledge cutoff) read five outcome-blinded protocol fields: indication and eligibility, investigational drug and mechanism, comparator regimen, primary clinical endpoint, and target tissue or assay platform (Fig. 1a; Supplementary Note 1). Before any patient outcomes or treatment assignments are seen, the model proposes signed pathway gene modules that weight target dependency genes positively and bypass resistance or comparator-responsive genes negatively. A privacy-preserving local computing sandbox then checks whether candidate genes are reliably expressed in human disease tissue while physically excluding outcomes, treatment assignments, and patient identifiers, returning only summary statistics aggregated across at least five samples (*k* ≥ 5)^18^ (Methods).

Clinical teams can then deploy PRIMER without trial data (PRIMER-Ref) before trial biopsies exist, or PRIMER with phase II data (PRIMER-IPD) once randomized phase II biopsies and outcomes are available. Before phase II initiation, after single-arm or unprofiled studies, or during ongoing blinded phase III follow-up, PRIMER-Ref runs strictly on independent human disease reference tissue from the matching organ to lock single-biopsy responder scores and 65th-percentile companion diagnostic (CDx) cutoffs. Once randomized phase II molecular individual participant data (IPD) are collected, PRIMER-IPD evaluates the protocol-derived pathway score on phase II baseline biopsies and standardizes it across the phase II cohort as a prior anchor (Methods). It then calibrates residual pathway weights on observed treatment responses using empirical Bayes shrinkage around an orthogonalized R-learner, a causal machine learning estimator that separates differential treatment benefit from baseline prognosis^9,11^. Empirical Bayes shrinkage keeps small phase II cohorts anchored to the pathway prior while allowing larger cohorts to reweight or overrule inaccurate biological hypotheses (Supplementary Note 2). Both workflows then compute Bayesian phase III PPoS, i.e., the predicted probability that a phase III trial will meet its primary endpoint^19^. Comparing PPoS across candidate designs guides whether to stop for futility, restrict enrollment to biomarker-positive patients, or use graphical co-primary testing, i.e., testing all patients and the biomarker-positive subgroup together while holding the one-sided FWER below 2.5%^20,21^. Figure 1b illustrates this workflow in renal cell carcinoma, from a blinded phase II IMmotion150 protocol masked by sunitinib control to biomarker-enriched selection above the 23.6% gate and progression-free survival (PFS) stratification in JAVELIN Renal 101.

To evaluate PRIMER across clinical drug development without circularity between biomarker discovery and confirmatory testing, we curated four complementary clinical and molecular resources (Fig. 1c, Methods, and Supplementary Note 1). First, we assembled 57 unlabelled human baseline disease tissue reference atlases (*N* = 18 to 986 samples; 11,201 to 27,717 official HUGO Gene Nomenclature Committee gene symbols^23^). Second, systematic screening yielded 38 registered phase II pharmacologic randomized comparisons (3,025 unique participants across 24 trial clusters, 22 trials, and 11 diseases; *N* = 30 to 294; Supplementary Table 1A) for responder discovery, sensitivity, and routing benchmarks. Third, we curated 22 independent completed phase III randomized molecular IPD comparisons across 18 trials (5,341 unique participants across solid tumors, hematologic malignancies, autoimmune disease, and critical illness; Supplementary Table 1B) to test cross-trial transfer and survival stratification. Fourth, under uniform ClinicalTrials.gov phase III superiority criteria, we curated 108 outcome-blinded phase III readouts completed from July to November 2026 (*N* = 79,693), after the June 2026 training knowledge cutoff of Claude Fable 5.2. Using the same criteria, we also curated 207 ongoing blinded phase III trials (*N* = 225,329) with primary readouts expected through 2028.

### PRIMER identifies phase II responders and transfers to confirmatory phase III trials

Blinded pathway priors enabled reliable responder discovery across heterogeneous phase II trials where purely data-driven machine learning lacked statistical power. We compared PRIMER without trial data (PRIMER-Ref) and PRIMER with phase II data (PRIMER-IPD) across all 38 phase II randomized comparisons (Fig. 2a–d and Supplementary Table 2). Comparators comprised six cross-fitted causal machine learning estimators led by the orthogonalized R-learner^9^ alongside five additional causal learners, plus drug arm outcome regression^12^ and single primary drug target expression (Methods). Within each cohort, patients scoring in the top 35% of a model were classified as biomarker-positive predicted responders. Discovery was quantified by the responder contrast, defined clinically as how much more the drug benefited biomarker-positive than biomarker-negative patients (percentage points). Contrasts were pooled across heterogeneous studies by random-effects meta-analysis^24^ and across 24 trial clusters by shared-control cluster modeling, which accounts for multi-arm trials sharing a common control group^25^ (Methods).

**Figure 2.**
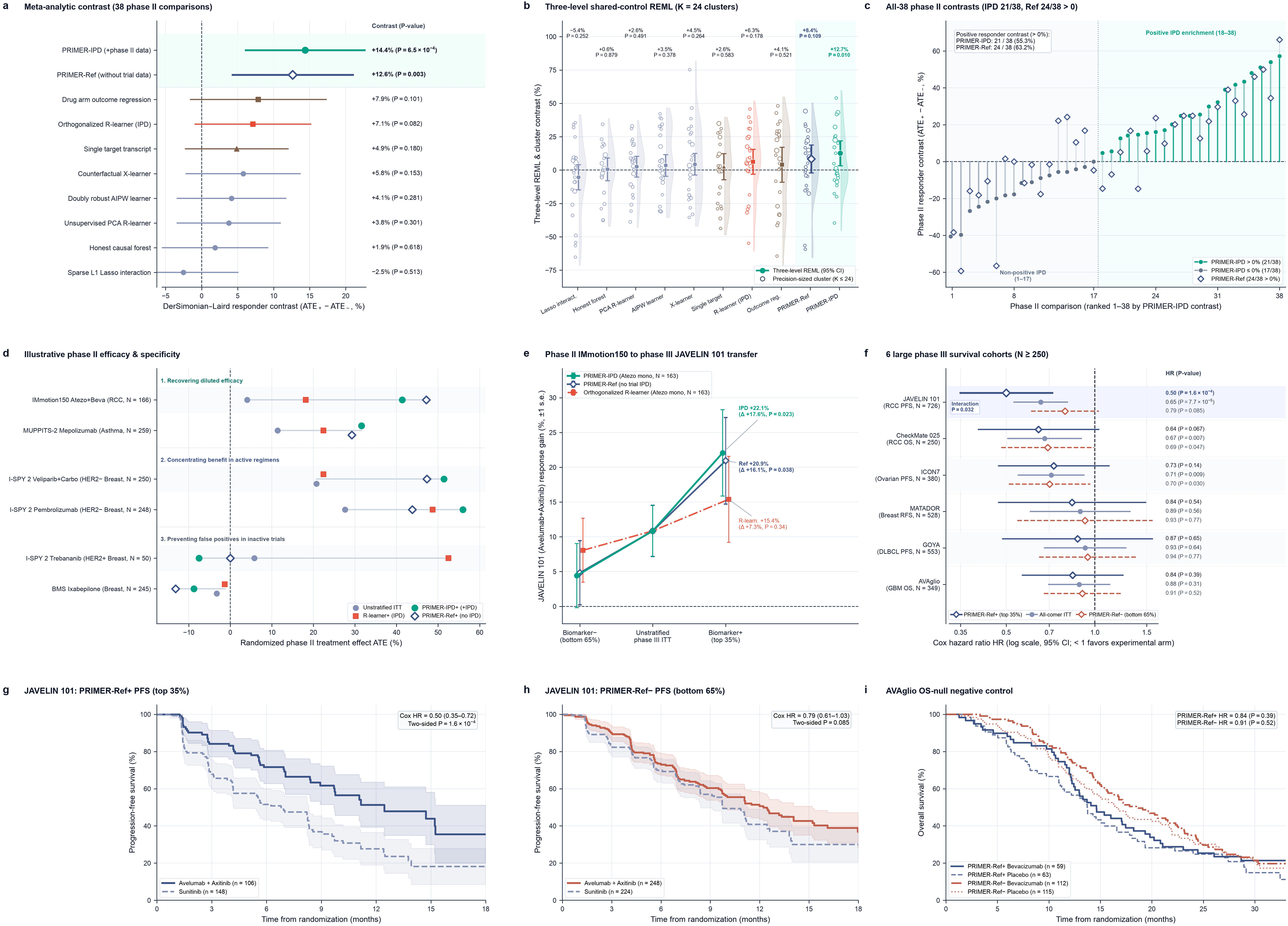
Phase II molecular responder discovery, cross-trial phase II to phase III transfer, and confirmatory phase III survival validation. **a,** DerSimonian–Laird random-effects responder contrast (ATE_+_ − ATE_−_, average treatment effect [ATE]; 95% confidence intervals [CIs], two-sided *P*-values) across 38 phase II comparisons, comparing PRIMER-Ref and PRIMER-IPD against drug arm outcome regression, the orthogonalized R-learner, single target transcript expression, and five additional causal learners. **b,** Dependence-aware three-level shared-control REML responder contrasts (point estimates, 95% CIs, and two-sided *P*-values) across all 10 estimators from a, overlaid on unclipped precision-sized cluster estimates (*K* ≤ 24 phase II clusters; Supplementary Table 2B). **c,** Ranked comparison-level responder contrasts across all 38 phase II comparisons for PRIMER-IPD (stems and circles; positive in 21 of 38, non-positive in 17) paired with PRIMER-Ref (open navy diamonds; positive in 24 of 38). **d,** Unstratified intention-to-treat (ITT) treatment effect (slate circles) versus top-35% efficacy under the orthogonalized R-learner (coral squares), PRIMER-Ref (open navy diamonds), and PRIMER-IPD (filled teal circles) across six phase II trials grouped into three clinical scenarios. Top to bottom, cohorts span IMmotion150 atezolizumab plus bevacizumab (*N* = 166), MUPPITS-2 mepolizumab (*N* = 259), I-SPY 2 veliparib plus carboplatin (*N* = 250), I-SPY 2 pembrolizumab (*N* = 248), I-SPY 2 trebananib HER2+ (*N* = 50), and BMS ixabepilone (*N* = 245). **e**, Cross-trial transfer without fitting to phase III outcomes (±1 s.e., contrasts Δ, and two-sided interaction *P*-values) from phase II IMmotion150 atezolizumab monotherapy (*N* = 163) to same-class phase III JAVELIN Renal 101 avelumab plus axitinib (*N* = 726) across PRIMER-IPD, PRIMER-Ref, and the orthogonalized R-learner. **f**, Confirmatory phase III Cox hazard ratios on a log scale (95% CIs and two-sided *P*-values for PRIMER-Ref-positive, all-comer ITT, and PRIMER-Ref-negative strata) across 6 large phase III survival cohorts (*N* ≥ 250). Cohorts span JAVELIN Renal 101 (*N* = 726), CheckMate 025 (*N* = 250), ICON7 (*N* = 380), MATADOR (*N* = 528), GOYA (*N* = 553), and AVAglio (*N* = 349). **g,h**, Kaplan–Meier progression-free survival curves (Greenwood 95% bands) in pathway-diluted JAVELIN Renal 101 within PRIMER-Ref-positive (g) and PRIMER-Ref-negative (h) strata. **i**, Kaplan–Meier overall survival curves in negative-control phase III AVAglio.

Both PRIMER workflows identified substantial differential treatment benefit across phase II trials, whereas data-driven causal learners and single-gene baselines failed to reach statistical significance (Fig. 2a–c and Supplementary Table 2). Without trial data, PRIMER-Ref achieved a pooled responder contrast of +12.6 percentage points (two-sided *P* = 0.003; positive in 24 of 38 comparisons). Calibrating pathway scores with phase II data in PRIMER-IPD raised the pooled responder contrast to +14.4 percentage points (two-sided *P* = 6.5 × 10^−4^; positive in 21 of 38 comparisons). Empirical calibration also preserved significant enrichment under shared-control cluster modeling across multi-arm platform studies (+12.7 percentage points, *P* = 0.010; Fig. 2b and Supplementary Table 2B). By contrast, the strongest causal machine learning baseline (orthogonalized R-learner) reached +7.1 percentage points, which PRIMER-IPD exceeded by +9.6 percentage points in paired cluster-adjusted testing (two-sided *P* = 0.044). Non-causal baselines conflated prognosis or target abundance with differential treatment benefit, reaching +7.9 percentage points for drug arm outcome regression and +4.9 percentage points for single target expression. The 17 comparisons without positive PRIMER-IPD contrasts reflected expected clinical boundaries: 14 tested regimens without significant overall efficacy (including BMS ixabepilone^26^, BELOB bevacizumab monotherapy^27^, and ARTE bevacizumab^28^) and 3 tested broadly active regimens (R668-AD-1307 dupilumab^29^ and I-SPY 2 pertuzumab plus trastuzumab or neratinib^30^).

Untreated metastatic renal cell carcinoma illustrates how PRIMER uncovers responders masked by an active control arm and transfers directly to confirmatory phase III survival without refitting (Figs. 1b and 2d,e; Supplementary Tables 1A,D). In phase II IMmotion150^6^, an active sunitinib control arm masked unstratified response in both the atezolizumab monotherapy arm (*N* = 163, −4.6% overall; Fig. 1b) and the atezolizumab plus bevacizumab combination arm (*N* = 166, +4.1% overall; Fig. 2d). Contrasting effector T cell inflammation against myeloid angiogenesis uncovered a +29.9% responder contrast on atezolizumab monotherapy (interaction *P* = 0.033; +21.8% in PRIMER-Ref). On atezolizumab plus bevacizumab, PRIMER-IPD raised treatment benefit in biomarker-positive responders from +4.1% overall to +41.4% (interaction *P* = 8.3 × 10^−5^, versus +18.2% for the orthogonalized R-learner). Pathway weights locked on phase II IMmotion150 atezolizumab monotherapy then transferred without refitting to same-class phase III JAVELIN Renal 101^31^ (avelumab plus axitinib versus sunitinib, *N* = 726; Fig. 2e). Locked PRIMER-IPD stratified phase III objective response (+22.1% versus +4.4%; contrast +17.6%, *P* = 0.023) and primary PFS (hazard ratio [HR] = 0.46 versus 0.83, interaction *P* = 0.0051). By contrast, the phase II-trained orthogonalized R-learner failed to stratify phase III response (+7.3% contrast) or PFS (HR of 0.58 versus 0.71; Supplementary Table 1D).

Across the remaining phase II and cross-trial cohorts, PRIMER consistently recovered diluted responders while preventing false subgroup claims in inactive regimens (Fig. 2d and Supplementary Tables 1A,D). In pediatric eosinophilic asthma (MUPPITS-2 mepolizumab, *N* = 259, +11.4% overall)^32^, prioritizing nasal *IL5* and eosinophil transcripts identified a +31.6% exacerbation-control gain in PRIMER-IPD responders (interaction *P* = 0.0039, versus +22.4% for the orthogonalized R-learner). In active neoadjuvant breast cancer^30^, PRIMER-IPD concentrated pathologic complete response (pCR) gains from +20.7% to +51.4% on I-SPY 2 veliparib plus carboplatin (*N* = 250, interaction *P* = 2.4 × 10^−5^, versus +22.4% for the R-learner) and from +27.6% to +56.0% on pembrolizumab (*N* = 248). Cross-platform transfer from I-SPY 2 microarrays to phase III BrighTNess RNA sequencing biopsies (*N* = 360)^33^ likewise favored PRIMER-Ref (+18.6% contrast) and PRIMER-IPD (+12.7%) over the R-learner (+10.5%). Conversely, in a small inactive human epidermal growth factor receptor 2 (HER2)-positive breast cancer cohort (I-SPY 2 trebananib, *N* = 50, +5.8% overall)^30^, the R-learner overfit noise into a spurious +52.5% subgroup claim (interaction *P* = 0.0022). Evaluated on the same patients, PRIMER-Ref (+0.0%) and PRIMER-IPD (−7.5%) remained null, matching null findings on ixabepilone (*N* = 245)^26^, BrighTNess veliparib add-on (*N* = 359)^33^, and GLARIUS to AVAglio glioblastoma transfer (*N* = 349; Supplementary Table 1D)^34,35^.

Even without prior trial molecular data, PRIMER-Ref generalized directly to independent confirmatory phase III trials across all three clinical regimes (Fig. 2f–i and Supplementary Tables 1B,C and 2B). We evaluated PRIMER-Ref across all 22 completed phase III molecular comparisons (5,341 unique participants across 18 trials, 15 lacking a matched public phase II cohort). Across the 21 active phase III comparisons, PRIMER-Ref achieved a cluster-adjusted responder contrast of +5.9 percentage points (*P* = 0.032), whereas within-trial orthogonalized R-learners yielded −0.2 percentage points (Methods). Across 6 large phase III survival cohorts (*N* ≥ 250, ≥ 100 events; Fig. 2f), PRIMER-Ref separated primary PFS in pathway-diluted JAVELIN Renal 101 (*N* = 726, HR = 0.50 in biomarker-positive patients versus 0.79 in biomarker-negative patients, interaction *P* = 0.0318; Fig. 2g,h)^31^. When clinical benefit was broad across the enrolled population, survival gains persisted across both strata to support all-comer inclusion, as in CheckMate 025 nivolumab (*N* = 250, overall survival [OS] HR = 0.64 versus 0.69)^36^ and ICON7 ovarian cancer^37^. Conversely, survival-null trials including AVAglio glioblastoma (*N* = 349, OS HR = 0.84 versus 0.91; Fig. 2i)^35^, MATADOR breast cancer^38^, and GOYA lymphoma^39^ showed no false subgroup splits (Supplementary Table 1C).

### Responder discovery replicates across large language models, tuning choices, and sequential enrollment

Responder discovery replicated across independent foundation models rather than depending on a single LLM (Fig. 3a, Methods, and Supplementary Table 2A). We evaluated PRIMER without trial data (PRIMER-Ref) and PRIMER with phase II data (PRIMER-IPD) across six LLMs from three model families (all training knowledge cutoffs on or before June 2026). Evaluated models spanned Anthropic Claude Fable 5.2 and Claude Opus 5.5, Google Gemini 4 Neon and Gemini 4 Carbon, and OpenAI GPT-6.2 Sol and GPT-6.2 Astra. Without trial data, PRIMER-Ref yielded positive pooled responder contrasts across all six models (+6.8% to +12.6%, reaching two-sided *P* < 0.05 in 5 of 6 models). Adding phase II calibration in PRIMER-IPD produced statistically significant pooled contrasts across all six models (+8.0% to +16.0%, all two-sided *P* ≤ 0.035), and an independently paraphrased protocol prompt yielded closely matching enrichment (+16.1%, *P* = 6.7 × 10^−5^; Supplementary Note 1).

**Figure 3.**
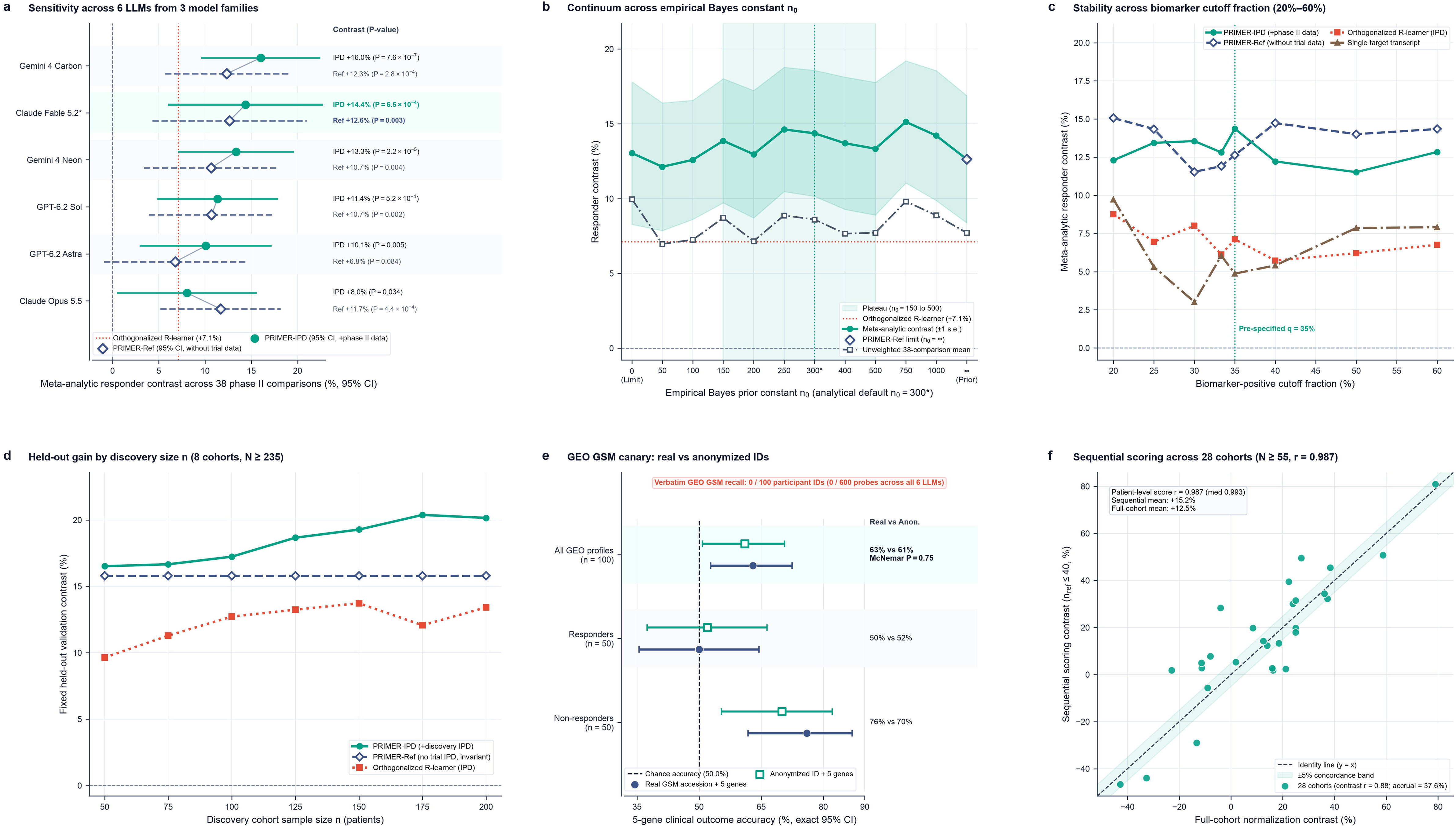
Multi-LLM sensitivity, hyperparameter stability, sample size scaling, patient identifier canary, and sequential accrual across phase II trials. **a,** Random-effects meta-analytic responder contrasts (95% CIs, two-sided *P*-values) across all 38 phase II comparisons for six LLMs across three model families (Claude Fable 5.2 marked with asterisk), comparing PRIMER-Ref (open navy diamonds) and PRIMER-IPD (filled teal circles) against the orthogonalized R-learner. **b,** Continuum across empirical Bayes prior constant *n*_0_ from 0 (unregularized residual limit) to ∞ (PRIMER-Ref limit, open navy diamond), showing meta-analytic contrast (±1 s.e. ribbon), unweighted 38-comparison mean, and orthogonalized R-learner reference (*n*_0_ = 300 marked). **c,** Meta-analytic responder contrast across biomarker positivity cutoff fractions from 20% to 60% for PRIMER-IPD, PRIMER-Ref, the orthogonalized R-learner, and single target transcript expression (vertical marker at *q* = 35%). **d,** Controlled discovery sample size scaling across *n* = 50 to 200 patients (mean responder contrast across 25 replications) evaluated on fixed disjoint held-out validation cohorts across all 8 phase II cohorts with *N* ≥ 235. **e,** Five-gene outcome accuracy (exact 95% Clopper–Pearson CIs; 50% chance) for Claude Fable 5.2 using real NCBI GEO GSM versus anonymized IDs across 50 non-responders, 50 responders, and all 100 profiles (McNemar *P* = 0.75; GSM recall 0/100, and 0/600 across six LLMs). f, Concordance across all 28 phase II comparisons (*N* ≥ 55) between full-cohort normalization and prospective one-by-one scoring locked on an initial unlabelled run-in of *n*_ref_ ≤ 40 patients (mean patient-score *r* = 0.987, median 0.993; cohort contrast *r* = 0.88).

Responder enrichment remained stable across prior weighting, biopsy standardization, randomization-ratio weighting, and companion diagnostic cutoff choices (Fig. 3b,c and Supplementary Tables 2A and 3A,C). Sweeping the empirical Bayes prior weight *n*_0_ around its analytical default (*n*_0_ = 300; Methods) produced a broad plateau from *n*_0_ = 150 to 500 (+13.0% to +14.6%, all two-sided *P* ≤ 0.0027; Fig. 3b). Replacing single-biopsy reference standardization with within-cohort Z-scores (+12.2%) or weighting for unequal randomization ratios (+14.1%) likewise preserved enrichment (Supplementary Table 2A). Across biomarker-positive cutoff fractions from 20.0% to 60.0%, both PRIMER-Ref and PRIMER-IPD outperformed single target expression and the orthogonalized R-learner at every threshold (Fig. 3c).

Phase II sample size governed how effectively empirical calibration refined initial pathway priors, while candid stratification showed the expected limits of small, mostly inactive cohorts (Fig. 3d and Supplementary Tables 3B and 4). We first ran controlled subsampling from *n* = 50 to 200 across all 8 phase II cohorts with *N* ≥ 235 using fixed held-out validation patients (Fig. 3d). PRIMER-IPD exceeded PRIMER-Ref (+15.8%) already at *n* = 50 (+16.5%), rose to +20.2% at *n* = 200, and outperformed the orthogonalized R-learner at every size (+9.6% to +13.4%). Across unsubsampled cohorts grouped by sample size (Supplementary Table 4), small phase II comparisons (*N* < 75, 20 comparisons mostly testing inactive drugs, with only 3 of 20 showing significant unstratified efficacy) did not yield positive average responder contrasts (−3.7% for PRIMER-Ref and −0.6% for PRIMER-IPD). By contrast, across medium (75 ≤ *N* < 200, 9 comparisons) and large (*N* ≥ 200, 9 comparisons) cohorts, PRIMER reached +17.8% to +22.9% versus +6.2% to +8.3% for the orthogonalized R-learner.

Operational clinical audits confirmed that responder scoring did not rely on memorized public patient records and functioned prospectively as patients enrolled one by one (Fig. 3e,f and Supplementary Table 5). Across 100 open-access National Center for Biotechnology Information Gene Expression Omnibus (NCBI GEO)^40^ patient profiles probed across all six LLMs, sample identifier recall was 0 of 600 (Supplementary Table 5A). Five-gene outcome classification accuracy with real sample identifiers likewise matched anonymized identifiers (63.0% versus 61.0%, *P* = 0.75; Fig. 3e). To mirror real-time trial screening across all 28 phase II comparisons with *N* ≥ 55, we locked assay standardization and the 65th-percentile CDx cutoff on an initial unlabelled run-in of up to 40 enrollees before scoring each subsequent patient sequentially (Methods). One-by-one scoring closely tracked full-cohort normalization (mean patient-level correlation *r* = 0.987) and preserved a +15.2% post-run-in responder contrast (Fig. 3f and Supplementary Table 5B).

### PRIMER improves phase III advancement and patient-selection decisions while controlling family-wise error rates

At the end of phase II, clinical teams must choose among three options: stopping a candidate for futility, enrolling only biomarker-positive patients, or testing all patients and biomarker-positive patients together via graphical co-primary testing^20,21^. Restricting enrollment magnifies treatment effect within responders at the cost of a smaller sample size for a fixed screening budget. PRIMER without trial data (PRIMER-Ref) and PRIMER with phase II data (PRIMER-IPD) weigh this trade-off on one probability scale using Bayesian phase III PPoS^19^ (Fig. 4a; Methods and Supplementary Note 2). Candidates stop when both co-primary and enriched PPoS fall below a null-calibrated futility gate (23.6% reference gate across the 38-comparison landscape at *N*_screen_ = 300), enter biomarker-enriched phase III when enriched PPoS exceeds co-primary PPoS, and otherwise enter graphical co-primary testing. Across all 38 phase II comparisons (Fig. 4a and Supplementary Table 6A), PRIMER-IPD recommended 6 futility stops, 9 biomarker-enriched trials (including 2 active-control regimens with non-positive overall phase II effects, IMmotion150 atezolizumab monotherapy^6^ and CHER-LOB lapatinib^41^), and 23 graphical co-primary trials. PRIMER-Ref agreed with PRIMER-IPD on 37 of 38 comparisons, compared with 28 of 38 for orthogonalized R-learner routing.

**Figure 4.**
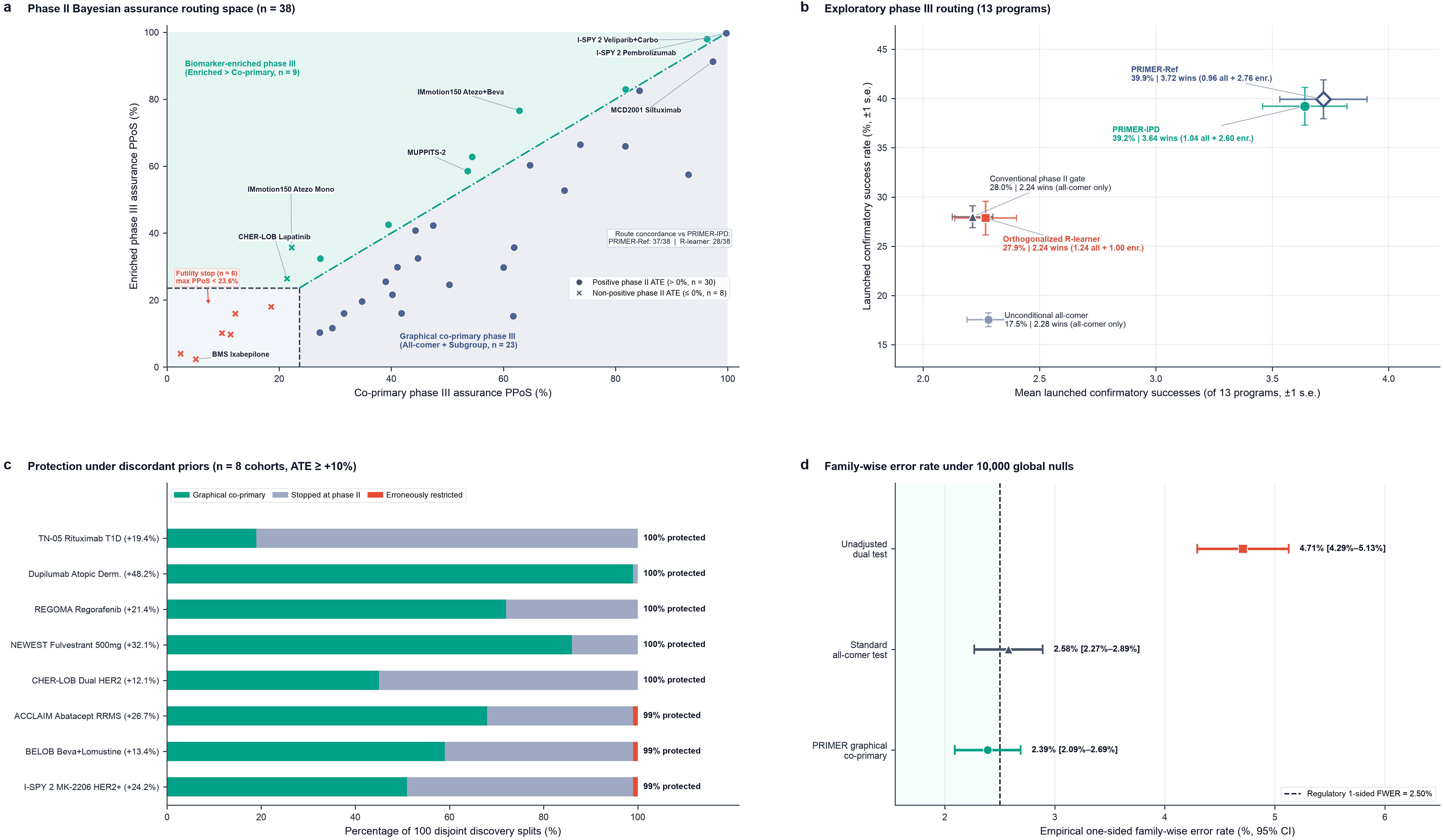
Confirmatory phase III Bayesian assurance routing, protection against erroneous subgroup restriction, and family-wise error rate control. **a,** Bayesian phase III assurance space across all 38 phase II comparisons (*N*_screen_ = 300; threshold 23.6%; circles and crosses mark positive and non-positive phase II ATE), spanning futility stops (*n* = 6), biomarker enrichment (*n* = 9), and graphical co-primary testing (*n* = 23). Route concordance versus PRIMER-IPD reached 37 of 38 for PRIMER-Ref and 28 of 38 for the orthogonalized R-learner (Supplementary Table 6A). **b,** Exploratory routing frontier (±1 s.e. across 25 replications, showing all-comer and restricted claims) across 13 programs (3 external pairs and 10 splits with *N* ≥ 140), comparing PRIMER-Ref and PRIMER-IPD against R-learner routing, conventional gating, and all-comer testing. **c**, Percentage of 100 disjoint discovery splits protected by PRIMER-IPD from erroneous subgroup restriction across all 8 phase II comparisons (ATE_all_ ≥ +10%) with discordant initial PRIMER-Ref contrasts (ΔATE_PRIMER-Ref_ < 0%; 99% to 100% protected). **d**, Empirical one-sided FWER (95% Monte Carlo intervals) across 10,000 global null phase III trials (*n* = 300) relative to the FWER = 2.50% limit (PRIMER co-primary 2.39%, standard all-comer 2.58%, unadjusted dual 4.71%).

Routing phase II candidates with PRIMER substantially raised confirmatory phase III success over standard unstratified gating and data-driven causal machine learning (Fig. 4b and Supplementary Tables 6B,C). We evaluated competing strategies in an exploratory 25-replication resampling benchmark across 13 programs under uniform prognostic covariate adjustment^42,43^. This benchmark combined three same-drug external phase II to phase III pairs (I-SPY 2 to BrighTNess, GLARIUS to AVAglio, and ARTE to AVAglio) with disjoint discovery and confirmatory splits of 10 phase II cohorts enrolling *N* ≥ 140. Among programs selected for advancement, confirmatory phase III success rose from 28.0% for standard unstratified gating and 27.9% for orthogonalized R-learner routing to 39.9% with PRIMER-Ref and 39.2% with PRIMER-IPD (compared with 17.5% without phase II gating). Noisy subgroup estimates prevented R-learner routing from improving upon standard gating, whereas PRIMER raised confirmatory success across both the 10 disjoint phase II splits and the three external pairs. On I-SPY 2 to BrighTNess, PRIMER succeeded in 25 of 25 replications versus 21 of 25 for R-learner routing, while all strategies avoided false wins on survival-null GLARIUS and ARTE to AVAglio (detailed win and claim breakdowns in Supplementary Tables 6B,C).

Published outcomes of subsequent confirmatory programs formed a concordant historical case series across all three PRIMER decision tiers (trial-by-trial source references indexed in Supplementary Note 3 and Supplementary Table 6A). Across the 38 unsplit phase II comparisons, 6 of 6 PRIMER-IPD and PRIMER-Ref futility stops failed subsequent confirmatory trials or halted without approval, exemplified by ixabepilone in TITAN^44^ and bevacizumab in AVAglio^35^ and EORTC 26101^45^. By contrast, R-learner routing promoted survival-null ARTE bevacizumab^28^ and discontinued I-SPY 2 trebananib^30^ while stopping active TRIO-US B07 dual HER2 blockade^46^. Second, among PRIMER-IPD’s 9 biomarker-enriched selections, none succeeded as unscreened therapy over active control, including trastuzumab emtansine (T-DM1) plus pertuzumab in KRISTINE^47^. Conversely, 4 of 4 regimens evaluated with a biomarker-defined or clinically enriched phase III population met a primary endpoint in that population, including IMmotion151^48^ (programmed death-ligand 1 [PD-L1]-positive PFS co-primary endpoint met; intention-to-treat OS not met) and eosinophilic asthma MENSA^49^. Third, among PRIMER-IPD’s 23 graphical co-primary selections (13 with confirmatory outcomes and 10 unlaunched after phase II), 6 of 6 with co-primary PPoS ≥ 70.0% met primary endpoints and earned US Food and Drug Administration (FDA) approval, including KEYNOTE-522 pembrolizumab^50^ and SOLO 1 and 2 dupilumab^51^. The remaining 7 intermediate-assurance launches reflected mixed confirmatory outcomes across 1 adjuvant win, 4 neoadjuvant-to-adjuvant endpoint splits, and 2 glioblastoma survival misses (Supplementary Note 3 and Supplementary Table 6A).

Even where PRIMER-Ref and PRIMER-IPD achieved similar overall advancement rates at modest discovery sample sizes, empirical calibration provided an essential safeguard whenever an initial biological hypothesis opposed human clinical response (Fig. 4c and Supplementary Table 6D). Across all 8 phase II comparisons with ≥ +10.0% overall gain where PRIMER-Ref pointed in the wrong subgroup direction, PRIMER-IPD prevented erroneous subgroup restriction in 99% to 100% of 100 discovery splits, routing candidates to co-primary testing or stopping. Finally, as a sanity check, across 10,000 simulated global null phase III trials (*n* = 300), graphical co-primary testing controlled the empirical one-sided FWER at 2.39%, within the 2.50% regulatory limit (versus 4.71% for unadjusted dual testing; Fig. 4d).

### PRIMER-Ref stratifies post-cutoff phase III readouts and preregisters ongoing trials

To test generalization after the model training knowledge cutoff, we evaluated PRIMER without trial data (PRIMER-Ref) on phase III superiority protocols across oncology, autoimmune and respiratory, cardiometabolic, neurological, and endocrine or rare genetic diseases (Fig. 5, Methods, and Supplementary Tables 7 and 8). Pre-evaluation outcome recall screening excluded one completed trial whose pre-cutoff interim continuation notice was recalled by the model (Methods). This left 108 outcome-blinded pivotal phase III trials with primary readouts from July 1 to November 21, 2026, after the June 2026 training knowledge cutoff (79,693 participants: 80 met and 28 missed or halted; outcome recall 0 of 108). Applying identical eligibility rules yielded 207 ongoing blinded phase III trials with completed accrual and primary readouts expected through 2028 (225,329 planned participants). Unlike phase II screening against a 23.6% null gate, PRIMER-Ref specifies a 50.0% Bayesian equipoise prior for unprofiled therapies already advancing in pivotal phase III. Consistent with FDA Enrichment Guidance on retaining biomarker-negative patients when lack of benefit is uncertain and pre-specifying overall-plus-subgroup co-primary alpha allocation^17^, PRIMER-Ref recommends co-primary testing when all-comer PPoS reaches ≥ 50.0%. It recommends biomarker enrichment when only enriched PPoS reaches ≥ 50.0%, and flags futility risk when both fall below 50.0% (Methods).

**Figure 5.**
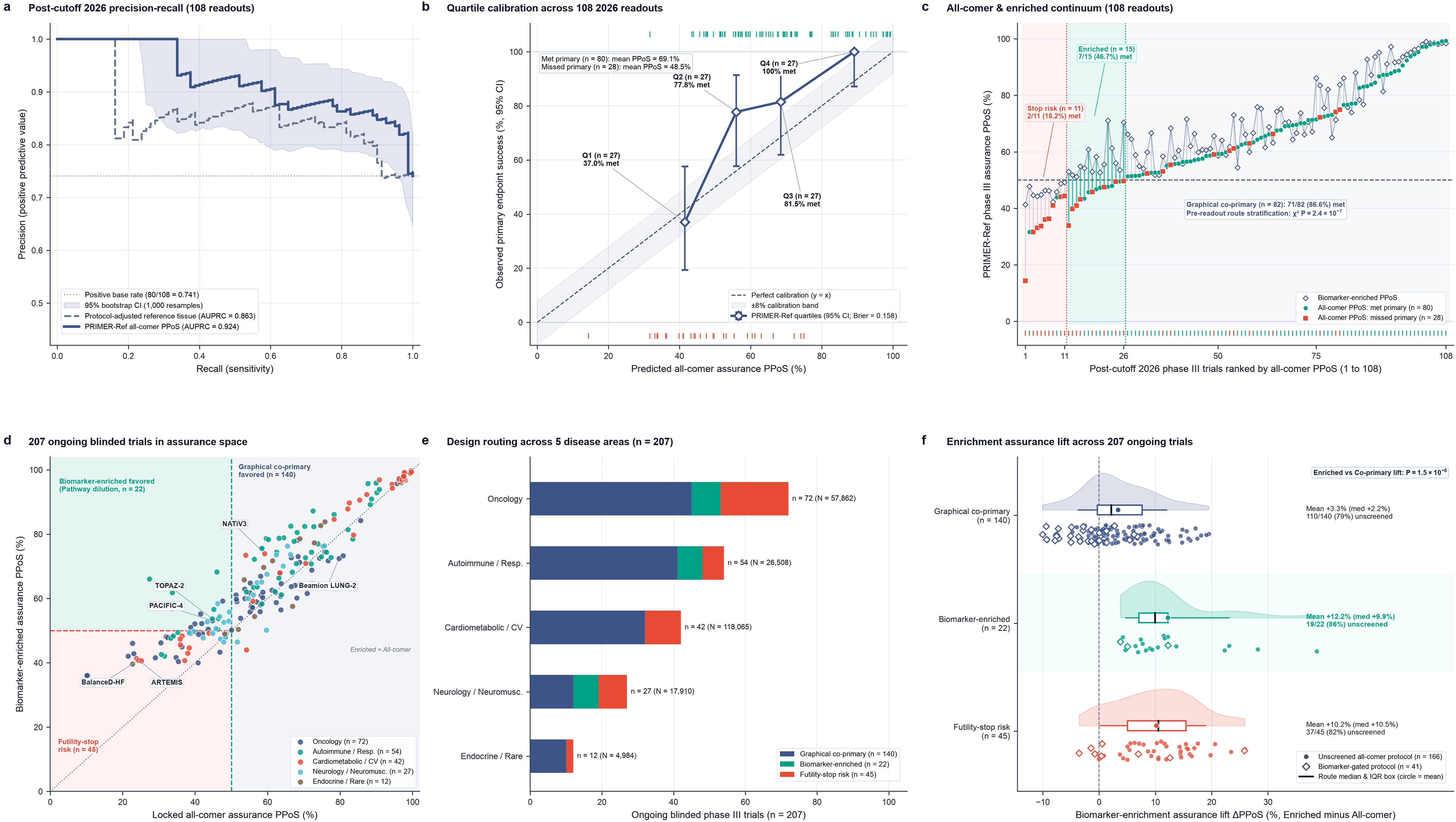
Multi-indication PRIMER-Ref evaluation across 108 post-cutoff 2026 phase III readouts (79,693 participants) and 207 preregistered ongoing phase III trials. **a,** Precision-recall curves for PRIMER-Ref all-comer PPoS (95% CI band; AUPRC 0.924, AUROC 0.817, *P* = 6.8 × 10^−7^) and protocol-adjusted reference tissue parameters (AUPRC 0.863, AUROC 0.700, *P* = 0.0017) across 108 blinded 2026 readouts (base rate 0.741; recall 0/108; Supplementary Table 7A). **b**, PRIMER-Ref quartile calibration plot (observed primary endpoint success rate with exact Clopper–Pearson 95% CIs along *y* = *x*; margin rug ticks show 80 positive trials at top and 28 negative trials at bottom). **c**, Ranked continuum across all 108 readouts connecting all-comer PPoS (teal circles, met primary; coral squares, missed primary) to biomarker-enriched PPoS (open navy diamonds) across stop-risk (*n* = 11), enriched (*n* = 15), and co-primary (*n* = 82) regimes (*χ*^2^ *P* = 2.4 × 10^−7^). **d**, Preregistered landscape of 207 ongoing, blinded phase III superiority trials (*N* = 225,329, expected readouts late 2026 to 2028) partitioned at the 50% equipoise boundary across futility-stop risk (*n* = 45), biomarker-enriched favored (*n* = 22), and graphical co-primary favored (*n* = 140) regimes. **e**, Preregistered routing across the five therapeutic areas (*n* = 207). **f**, Raincloud distributions of biomarker-enrichment assurance lift (ΔPPoS, enriched minus all-comer) across all 207 ongoing trials by routing regime (Mann–Whitney *P* = 1.5 × 10^−6^ between enriched and co-primary routes), distinguishing unscreened all-comer (*n* = 166) from biomarker-gated (*n* = 41) protocols.

Blinded PRIMER-Ref predictions strongly stratified primary endpoint success across post-cutoff phase III trials, anchored directly by pathway expression in independent human reference tissue (Fig. 5a–c and Supplementary Table 7A). Across the 108 post-cutoff trials, observed primary endpoint success separated from 86.6% (71/82) for co-primary recommendations to 46.7% (7/15) for biomarker enrichment and 18.2% (2/11) for futility risk (Pearson *χ*^2^ *P* = 2.4 × 10^−7^; Fig. 5c). These three tiers reflect PRIMER-Ref’s design recommendations for each protocol as registered: when eligibility criteria already selected the target pathway and prior evidence supported efficacy, trials entered the co-primary tier and achieved 88.9% (48/54) primary endpoint success. By contrast, none of the 15 enrichment-recommended trials selected for the specific target pathway (13 enrolled unscreened patients and 2 used broad receptor criteria), so their 46.7% (7/15) success reflected unenriched testing and matched PRIMER-Ref’s 45.3% mean predicted rate (versus 57.2% with enrichment). Beyond these three discrete tiers, PRIMER-Ref’s predicted probability that each trial would meet its primary endpoint in its enrolled population separated successful from unsuccessful trials, reaching an area under the receiver operating characteristic curve (AUROC) of 0.817 (*P* = 6.8 × 10^−7^) and an area under the precision-recall curve (AUPRC)^52^ of 0.924 relative to a 0.741 (80/108) positive base rate (Brier score 0.158; Fig. 5a). Observed primary endpoint success rose monotonically across predicted PPoS quartiles from 37.0% to 77.8%, 81.5%, and 100.0% (Fig. 5b). Notably, pathway responder prevalence in independent human reference tissue alone separated successful from unsuccessful trials before any trial data existed (mean 57.5% versus 49.8%, *P* = 0.0028), and the protocol-adjusted reference tissue score alone reached an AUROC of 0.700 (*P* = 0.0017).

Individual post-cutoff readouts illustrate how reference tissue checks diagnose pathway dilution before unblinding (Fig. 5c and Supplementary Table 7B). PRIMER-Ref assigned high all-comer PPoS when eligibility selected the target alteration or when target biology was broadly expressed, as in *ERBB2*-positive breast cancer (SHR-A1811, NCT06057610, 87.3%) and mast cell *KIT* depletion in chronic urticaria (EMBARQ-CSU1, NCT06445023, 98.5%), both meeting primary endpoints. In the biomarker-enrichment regime, abundant tissue target expression supported gastroesophageal *TACSTD2* antibody-drug conjugate TroFuse-015 (NCT06356311, all-comer 47.3% to enriched 52.8%), which met its primary endpoint. Conversely, first-line estrogen receptor-positive breast cancer enrolled without *ESR1* mutation selection (SERENA-4, NCT04711252, 45.8% to 53.0%) missed its unstratified primary endpoint. In atherosclerotic cardiovascular disease on intensive lipid-lowering therapy (ZEUS, NCT05021835, *N* = 6,385), residual non-interleukin-6 vascular risk compressed all-comer PPoS to 31.7% in the futility-risk regime, matching its missed primary endpoint.

Finally, PRIMER-Ref locked prospective biomarker cutoffs and trial design recommendations across ongoing blinded phase III trials before clinical readout (Fig. 5d–f, Supplementary Note 4, and Supplementary Table 8). Applying the identical pipeline to all 207 ongoing trials (225,329 planned participants, readouts expected late 2026 to 2028), we sealed gene modules, CDx cutoffs, and design recommendations under cryptographic SHA-256 pre-registration digests, tamper-evident digital fingerprints verifying that predictions were locked before unblinding. Across the five disease areas (Fig. 5e), PRIMER-Ref recommended graphical co-primary testing for 140 trials (92,690 planned participants), including *ERBB2*-mutant lung cancer Beamion LUNG-2 (NCT06151574, 79.7%) and steatohepatitis NATiV3 (NCT04849728, 59.2%). It flagged 45 trials enrolling 117,190 planned participants for futility risk, including heart failure BalanceD-HF (NCT06307652, 24.4%) and post-infarction ARTEMIS (NCT06118281, 23.8%). PRIMER-Ref also identified 22 trials (15,449 planned participants) where enrichment lifted predicted PPoS from below 50.0% in all patients to at least 50.0% in biomarker-positive patients (mean lift +12.2% versus +3.3% across co-primary protocols, *P* = 1.5 × 10^−6^; Fig. 5f). Notably, 19 of these 22 enrichment-favored trials enrolled 10,394 planned participants without baseline biomarker screening, including lung cancer PACIFIC-4 (NCT03833154, 44.8% to 53.1%) and lupus TOPAZ-2 (NCT04961567, 44.7% to 53.7%). Because regulatory guidelines require primary or co-primary subgroup analyses to be pre-specified prior to database lock^16,17^, sponsors with banked baseline biospecimens in these ongoing trials can prospectively adopt graphical co-primary testing in their statistical analysis plan before unblinding.

## Discussion

Late-stage clinical development has long faced a false choice between relying on uncalibrated biological intuition and searching high-dimensional molecular assays in small phase II cohorts. Uncalibrated mechanistic hypotheses alone can miss unexpected human resistance or comparator-mediated masking, whereas purely data-driven causal machine learning overfits cohort noise at typical phase II sample sizes and fails to generalize in phase III. PRIMER resolves this tension by turning outcome-blinded LLM protocol reasoning into a testable pathway prior verified on independent human reference tissue, then calibrating that prior with randomized clinical outcomes and feeding it into error-controlled Bayesian phase III trial design. Subgroup hypotheses are thereby locked before unblinding and empirically disciplined rather than mined post hoc after a failed confirmatory trial.

In clinical practice, PRIMER without trial data (PRIMER-Ref) and PRIMER with phase II data (PRIMER-IPD) support sponsors, trialists, and regulators at two concrete decision milestones. First, at the end-of-phase II go/no-go and enrichment milestone, teams with randomized phase II biopsies deploy PRIMER-IPD (or PRIMER-Ref after single-arm or unprofiled studies) to separate true biological responders from comparator-responsive patients while allowing empirical outcomes to override inaccurate priors before phase III commitment. Explicitly modeling comparator pathways is especially important in modern clinical trials where active control arms administer checkpoint inhibitors, anti-angiogenic kinase inhibitors, anti-HER2 antibodies, or intensive cardiometabolic regimens that mask unstratified efficacy. Second, in ongoing unscreened phase III trials prior to database lock, sponsors with banked baseline biospecimens can run PRIMER-Ref on our 57 reference atlases or an internal disease biobank. Stakeholders can thereby pre-specify a locked CDx cutoff and graphical co-primary testing in the statistical analysis plan under International Council for Harmonisation (ICH) E9 and FDA Enrichment Guidance^16,17^.

Coupling biologically grounded responder scores with Bayesian phase III PPoS^19^ also resolves the fundamental trade-off between treatment effect size and eligible sample size. Restricting phase III enrollment to biomarker-positive patients concentrates clinical efficacy within biological responders but shrinks enrolled sample size for a fixed screening budget, whereas graphical co-primary testing^20,21^ retains all-comer enrollment while testing all patients and biomarker-positive patients together under strict one-sided FWER control. Evaluating both designs on one predictive probability scale showed that decision routing is only as strong as the biomarker feeding it. Noisy data-driven causal machine learning routing failed to improve confirmatory success over conventional unstratified phase II gating, whereas PRIMER priors and empirical Bayes calibration substantially increased confirmatory phase III success while protecting broadly active therapies from erroneous subgroup restriction.

Four complementary safeguards establish that PRIMER acts through mechanistic pathway biology rather than recalled patient records or trial outcomes. These include 0 of 600 sample identifier recall across six LLMs, cross-drug survival transfer from phase II atezolizumab to phase III avelumab plus axitinib without refitting, blind primary endpoint stratification across 108 post-cutoff 2026 trials, and SHA-256 pre-registration of 207 ongoing trials. Even with these safeguards, three limitations clarify where PRIMER applies today and how it can be extended. First, very small phase II cohorts (*N* < 75, mostly testing inactive regimens) did not yield positive average responder contrasts, indicating that reliable empirical subgroup calibration requires adequately sized randomized phase II studies. Second, only three public randomized molecular IPD pairs linked phase II and phase III cohorts for the exact same regimen, motivating our hybrid 13-program resampling benchmark and continued prospective tracking as ongoing trials report primary readouts. Third, bulk transcriptomics and serum proteomics do not capture spatial cell-to-cell architecture, post-translational signaling, or on-treatment resistance, although PRIMER’s privacy-preserving *k* ≥ 5 sandbox can extend directly to spatial omics, single-cell atlases, liquid biopsies, and digital pathology behind clinical firewalls.

In summary, PRIMER unites blinded LLM pathway priors, privacy-preserving human reference tissue verification, empirical phase II calibration, and error-controlled Bayesian trial design in one clinical framework. By locking auditable responder scores before unblinding and guiding when to stop, enrich, or test all patients and biomarker-positive patients together, PRIMER offers a practical path to reduce late-stage attrition and deliver new therapies to the patients most likely to benefit.

## METHODS

Methods are available in the **Methods** section.

## ACKNOWLEDGEMENTS

Research reported in this work was supported by National Cancer Institute under Award Numbers R01CA263494, U01CA293883, and P30CA016672; and the Sabin Family Fellowship. The content is solely the responsibility of the authors and does not necessarily represent the official views of the National Institutes of Health.

## Methods

### Clinical trial molecular IPD cohorts and 57-atlas human reference tissue bank

We curated randomized molecular individual participant data (IPD) cohorts through systematic repository screening under pre-specified inclusion and exclusion criteria (Supplementary Note 1). Screened repositories comprised NCBI GEO^40^, ArrayExpress, National Institute of Allergy and Infectious Diseases (NIAID) ImmPort, Immune Tolerance Network (ITN) TrialShare, Cancer Research Institute iAtlas, and published trial supplements. Every eligible cohort met five pre-specified inclusion criteria. First, trials used a parallel-group randomized controlled design with an active comparator or placebo arm, excluding non-randomized run-in phases and technical replicates. Second, cohorts reported individual clinical efficacy outcomes rather than gene-expression surrogate scores. Third, trials evaluated a pharmacologic drug or biologic rather than allergen extracts or autologous cell transplantation. Fourth, participants underwent pre-treatment transcriptomic profiling (microarray, RNA sequencing [RNA-seq], or NanoString) or serum SomaScan proteomic profiling (MCD2001^53,54^, GSE217351). Fifth, biospecimens matched the primary anatomical compartment of disease pathology. Localized solid tumors, skin disorders, and mucosal inflammatory diseases required target organ biopsies (colonic mucosa in UNIFI^55^; lesional skin in dupilumab R668-AD-1307^29^, ACCEPT^56^, and AMAGINE^57^; nasal epithelium in MUPPITS-2^32^). Peripheral blood profiling was permitted only for systemic hematologic, critical care, or autoimmune disorders (TrialNet TN-05^58^, TN-09^59^, and AbATE^60^ type 1 diabetes, ASJ02 Sjögren’s syndrome^61^, ACCLAIM multiple sclerosis^62^, MCD2001 Castleman disease^53^, PREVAIL critical illness^63^, and CORTICUS septic shock^64^). Compartment verification therefore excluded peripheral blood leukocyte profiling in intracranial glioblastoma (GSE318645; Supplementary Note 1).

To prevent circularity between phase II biomarker discovery and confirmatory phase III validation, we partitioned all eligible IPD cohorts strictly by registered trial phase into two disjoint sets, with all trial-by-trial source references indexed in Supplementary Note 1 and Supplementary Tables 1A,B. The phase II discovery set comprises 38 registered phase II pharmacologic randomized comparisons (3,025 unique participants across 24 clusters, 22 trials, and 11 diseases; 4,393 comparison observations, *N* = 30 to 294), excluding phase I/II, phase II/III, and phase III studies. Evaluated solid-tumor phase II cohorts included I-SPY 2^30^, BMS CA163-100^26^, CHER-LOB^41^, TRIO-US B07^46^, IMmotion150^6^, BELOB^27^, ARTE^28^, and GLARIUS^34^, alongside five additional breast, colorectal, and glioblastoma trials (Supplementary Note 1 and Supplementary Table 1A). The confirmatory phase III validation set comprises 22 completed phase III randomized molecular IPD comparisons across 18 trials (5,341 unique participants). Evaluated oncology and hematologic survival and cross-trial cohorts included JAVELIN Renal 101^31^ (*N* = 726), CheckMate 025^36^ (*N* = 250), MATADOR^38^ (*N* = 528), BrighTNess^33^ (*N* = 482), ICON7^37^ (*N* = 380), AVAglio^35^ (*N* = 349), and GOYA^39^ (*N* = 553). The confirmatory set also included autoimmune and critical-care trials (UNIFI^55^, AMAGINE^57^, ACCEPT^56^, and CORTICUS^64^), alongside seven additional oncology and myeloma phase III trials (Supplementary Note 1 and Supplementary Table 1B). In parallel, we assembled 57 unlabelled human baseline disease tissue reference cohorts from NCBI GEO (*N* = 18 to 986 samples) with anatomical compartment matching and zero trial overlap. Each atlas contained 11,201 to 27,717 HUGO Gene Nomenclature Committee (HGNC)^23^ symbols harmonized against official NCBI Gene human symbol annotations.

### Blinded biological reasoning, privacy-preserving local sandbox, and PRIMER-Ref scoring

We executed all large language model (LLM) calls in stateless, single-turn sessions with web browsing, filesystem access, shell execution, and external plugins disabled, using Anthropic Claude Fable 5.2 (June 2026 training knowledge cutoff) as the primary model. Before every call, regular-expression guards verified that prompts excluded trial registration identifiers (NCT, EudraCT, ISRCTN), GEO series or sample (GSM) accessions, trial acronyms, investigator surnames, and clinical outcome statistics. Supplementary Note 1 reproduces the verbatim primary, paraphrased, and ClinicalTrials.gov blinded protocol prompts. The agent received five blinded protocol fields: clinical indication and eligibility criteria, investigational agent and mechanism, comparator regimen, primary endpoint, and assay platform or tissue compartment. From these inputs, it proposed signed HGNC gene modules partitioned into target dependency features (*G*_+_, weights *w*_g_ > 0) and bypass resistance or comparator features (*G*_−_, weights *w*_g_ > 0). The agent also specified treatment-invariant prognostic features forming the baseline covariate *W_i_* in molecular IPD cohorts and comparator pathway features (*G*_ctrl_) in unprofiled ClinicalTrials.gov protocols.

An isolated local Python sandbox verified candidate gene modules while physically excluding clinical outcomes *Y*, treatment assignments *T*, and sample identifiers. Static syntax validation blocked external imports and input/output and enforced *k* ≥ 5 sample aggregation on every query^18^; automated audits across all 375 sandbox execution logs confirmed zero sample identifier or patient-level disclosures. When target trial omics IPD were unavailable, PRIMER-Ref ran the sandbox exclusively on the anatomically matched external human reference cohort *X*_ref_ after applying any protocol-specified baseline biomarker eligibility gate. On *X*_ref_, the sandbox retained the set *H*_20_ of features at or above the 20th between-sample standard deviation percentile alongside measured primary drug targets *g*^∗^, defining *G̃*_+_ = (*G*_+_ ∩ *H*_20_) ∪ ({*g*^∗^} ∩ *G*_+_) and *G̃*_−_ = *G*_−_ ∩ *H*_20_. To remove platform scaling shifts so individual patient biopsies can be scored prospectively without cohort batch adjustment, whole-transcriptome profiles *x_i_* (*P_i_* ≥ 1,000 features) first underwent within-biopsy rank-normal transformation *x̃_i_*_g_ = Φ^−1^(rank_g_(*x_i_*)/(*P_i_* + 1)). Each feature was then standardized against reference tissue means *μ̂*_ref,g_ and standard deviations *σ̂*_ref,g_ as *z_i_*_g_ = (*x̃_i_*_g_ − *μ̂*_ref,g_)/(*σ̂*_ref,g_ + 10^−8^). Targeted panels (*P_i_* < 1,000) and pre-standardized matrices used within-cohort Z-scores in multi-patient trial benchmarks and reference-locked raw feature moments for prospective single-biopsy scoring, filtered on *X*_ref_. PRIMER-Ref standardized weight-normalized module contrasts strictly against the reference cohort’s locked score mean *μ̂_S_*_,ref_ and standard deviation *σ̂_S_*_,ref_ without target trial re-standardization, ensuring exact single-biopsy (*n* = 1) invariance:

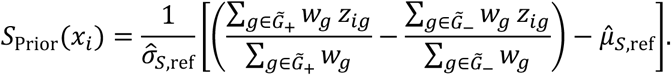

On external reference tissue *X*_ref_, PRIMER-Ref locked the 65th-percentile companion diagnostic (CDx) threshold *τ*_CDx_ = *Q̂*_0.65_(*S*_Prior_(*X*_ref_)) for biopsy scoring. For unprofiled ClinicalTrials.gov protocols, the sandbox computed *τ*_CDx_ from the atlas Z-score module contrast ∑ *w*_g_ *Z*_g_/√|*G*| across measured candidate genes while archiving *H*_20_-screened modules. It also locked two reference tissue dilution summaries in closed form (Supplementary Notes 1 and 2). Effective target pathway responder prevalence *q*_eff_(*X*_ref_) ∈ [0.15, 0.90] averages eligible-atlas *τ*_CDx_ exceedance, median target-module expression percentile, and intra-module correlation scaled by protocol heterogeneity. Comparator pathway co-expression overlap *ρ*_ctrl_(*X*_ref_) ∈ [0, 0.85] scales protocol comparator activity by empirical co-expression between *G*_+_ and *G*_ctrl_ on *X*_ref_.

### Empirical Bayes pathway calibration in PRIMER-IPD

When randomized phase II molecular IPD (*X*, *T*, *Y*) were available, PRIMER-IPD evaluated the protocol-derived pathway module contrast on the phase II baseline biopsies *X* and standardized it to zero mean and unit variance across the phase II cohort to form the prior anchor *S̃*_Prior_(*X*). Inside five-fold *T* × *Y*-stratified cross-fitting, PRIMER-IPD calibrated this prior anchor on observed trial outcomes via a prior-offset orthogonal R-learner^9,11^. Within each training fold, Gram–Schmidt projection mapped the *d_φ_* measured candidate pathway features *F*(*X*) into the subspace orthogonal to *S̃*_Prior_(*X*), denoted *F*_⊥_(*X*), so empirical refinement adjusted only pathway directions not already captured by the pathway prior. Inside each fold, outcomes were centered on baseline prognosis and fold-level main treatment effect to form *Ỹ*, and treatment assignment was centered as *T̃* = *T* − *T̄*. Ridge regression^65^ then estimated residual treatment-interaction weights *β̂*_⊥_(*n*_0_) along *F*_⊥_(*X*) under empirical Bayes penalty *λ*(*n*_0_) = *n*_0_√(*d_φ_*/10) V̂ar(*T̃*), yielding the held-out responder score:

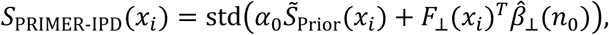

where *α*_0_ = 0.16 sets the prior interaction scale. Reflecting exploratory phase II screening conventions (80% power at one-sided *α* = 0.10, matching the empirical phase II median *N* = 72), an unstratified main-effect screen at Δ ≈ 24% requires *n*_main_ ≈ 68 participants. Multiplying by the interaction variance inflation factor [*q*(1 − *q*)]^−1^ = 4.40 at *q* = 0.35 gives *n*_0_ = 4.40 × 68 ≈ 300.

Consequently, lim_*n*/*n*₀→0_*S*_PRIMER-IPD_(*X*) = *S̃*_Prior_(*X*) identically in small cohorts, whereas larger phase II trials progressively reweight or override discordant initial hypotheses (Supplementary Note 2). Under unequal randomization ratios (*T̄* treated fraction), we also evaluated scaling the penalty via the effective randomized sample size *n*_eff_ = 4*nT̄*(1 − *T̄*).

### Cross-fitted causal machine learning and non-causal baseline estimators

To ensure symmetric out-of-sample comparisons across all molecular IPD cohorts, we evaluated PRIMER-IPD alongside six heterogeneous treatment-effect learners and two non-causal clinical baselines using identical five-fold *T* × *Y*-stratified outer cross-fitting^11^. All feature variance screening, standardization, principal component analysis (PCA) projection, and internal hyperparameter tuning were nested strictly inside each training fold, with out-of-fold predictions standardized within each held-out fold. Data-driven causal comparators comprised the Nie–Wager orthogonalized R-learner^9^ (primary causal baseline), Künzel counterfactual X-learner^66^, Kennedy doubly robust augmented inverse-probability-weighted (AIPW) learner^67^, Wager–Athey honest causal forest^10^ with locally centered outcomes, sparse L1-penalized Lasso^68^ treatment-by-biomarker interaction regression, and unsupervised PCA R-learner. Non-causal clinical baselines comprised five-fold cross-validated L2-penalized ridge outcome regression^12,65^ fit on treated-arm participants and single primary drug target transcript expression.

Specifically, inside each outer training fold, the primary causal baseline (Nie–Wager orthogonalized R-learner^9^) selected the top 1,000 transcripts by raw training-fold variance and standardized them using training-fold means and standard deviations. Three-fold *T* × *Y*-stratified inner cross-validated ridge regression estimated marginal nuisance outcomes *m̂*(*x_i_*) alongside the training-fold treatment propensity *ê* = *T̄*_tr_. Nested cross-validated ridge regression weighted by (*T_i_* − *ê*)^2^ then minimized the orthogonalized Robinson R-loss ∑*_i_*[(*Y_i_* − *m̂*(*x_i_*)) − (*T_i_* − *ê*)*τ*(*x_i_*)]^2^ + *α* ∥ *β* ∥_2_^2^ (Supplementary Note 2). On the 22 confirmatory phase III molecular comparisons (where zero-IPD PRIMER-Ref scored biopsies without accessing trial outcomes), the R-learner comparator was evaluated via the identical five-fold *T* × *Y*-stratified within-trial cross-fitting protocol and pooled across the 21 active phase III comparisons via three-level REML.

### Phase II responder discovery benchmark, cross-trial transfer, and phase III survival validation

Across all 38 phase II discovery comparisons and 22 confirmatory phase III comparisons, we evaluated every estimator symmetrically at each cohort’s 65th percentile (defining the top *q* = 0.35 predicted responder subgroup with deterministic seeded tie-breaking). Within each comparison *k*, we estimated unpooled Neyman–Welch treatment-minus-control average treatment effects (ATEs) across all participants (*τ*^_all,*k*_), biomarker-positive participants (*τ*^_+,*k*_), and biomarker-negative participants (*τ*^_−,*k*_), defining responder contrast as Δ̂*_k_* = *τ*^_+,*k*_ − *τ*^_−,*k*_ with two-sided Wald interaction tests. We pooled responder contrasts across comparisons using both inverse-variance DerSimonian–Laird random-effects meta-analysis^24^ and a dependence-aware three-level restricted maximum likelihood (REML) model^25^ across *K* = 24 phase II clusters and 18 phase III trials. Three-level and random-effects sensitivity models incorporated Agresti–Caffo binary interaction variances^69^, Hartung–Knapp–Sidik–Jonkman (HKSJ) adjustments^70,71^, patient-level shared-control bootstrap covariances (*B* = 1,000), CR2 small-sample robust variance estimation^72^, and *t*(*m* − 1) inference (Supplementary Table 2B), alongside paired two-sided Wilcoxon signed-rank tests.

To evaluate external phase II to phase III generalization without fitting to phase III outcomes, PRIMER-IPD combined phase II-fitted orthogonal residual pathway weights with each target protocol’s reference-locked prior score across shared transcripts. We also applied phase II-trained nested cross-validated orthogonalized R-learner weights directly and evaluated all estimators symmetrically at the target cohort’s 65th percentile (Supplementary Table 1D). In renal cell carcinoma, models locked on phase II IMmotion150^6^ (atezolizumab monotherapy or atezolizumab plus bevacizumab versus sunitinib) transferred to same-class phase III JAVELIN Renal 101^31^ (avelumab plus axitinib versus sunitinib; 19,843 shared transcripts). Same-drug transfers linked phase II I-SPY 2^30^ microarrays to phase III BrighTNess^33^ RNA-seq biopsies (17,286 shared transcripts across the veliparib plus carboplatin active comparison and veliparib add-on comparison) and phase II GLARIUS^34^ to phase III AVAglio^35^ bevacizumab in glioblastoma (650 shared transcripts). Across 6 large confirmatory phase III survival cohorts (*N* ≥ 250, ≥ 100 events), we estimated Kaplan–Meier survival curves with Greenwood 95% confidence intervals (CIs), within-stratum Cox proportional hazards models, likelihood-ratio treatment-by-biomarker interaction tests, and Schoenfeld proportional hazards diagnostics^73^ (Supplementary Table 1C).

### Multi-LLM sensitivity analyses, sample size scaling, and operational audits

To assess robustness across foundation models, we replicated PRIMER-Ref and PRIMER-IPD across six LLMs from three model families: Anthropic Claude Fable 5.2 and Opus 5.5, Google Gemini 4 Neon and Carbon, and OpenAI GPT-6.2 Sol and Astra. All six models had training knowledge cutoffs on or before June 2026, and we further tested an independently paraphrased protocol prompt (Supplementary Table 2A). Hyperparameter and normalization sweeps varied the prior sample size constant *n*_0_ ∈ [0, ∞], compared single-biopsy reference rank-normal standardization against within-cohort Z-scores, tested *n*_eff_ randomization-ratio weighting, and swept biomarker positivity cutoffs across *q* ∈ [0.20, 0.60] (Supplementary Tables 3A,C). To isolate discovery sample size effects without cross-trial confounding, we held out fixed validation sets across 25 stratified replications in all 8 phase II cohorts enrolling *N* ≥ 235 (≥ 39 validation patients per cohort). Nested discovery accrual varied across *n* ∈ {50, 75, 100, 125, 150, 175, 200}, complemented by unsubsampled stratification across small (*N* < 75), medium (75 ≤ *N* < 200), and large (*N* ≥ 200) cohorts (Supplementary Tables 3B and 4).

Two operational audits tested patient record de-memorization and prospective sequential accrual (Supplementary Table 5). First, we probed 100 open-access NCBI GEO participant profiles (50 responders and 50 non-responders) across all six LLMs (600 probes), pairing five baseline transcript Z-scores with either real GSM accessions or synthetic anonymized identifiers. We recorded GSM identifier recall and compared outcome classification accuracy via exact two-sided McNemar tests (Supplementary Table 5A). Second, we simulated prospective one-by-one enrollment across all 28 phase II comparisons with *N* ≥ 55. Variance filters, gene moments, and the 65th-percentile cutoff were locked strictly on an initial unlabelled run-in of *n*_ref_ = min(40, ⌊0.35*N*⌋) enrollees before scoring subsequent participants sequentially without lookahead (Supplementary Table 5B).

### Bayesian phase III assurance routing, resampling simulations, and error rate control

To evaluate candidate phase III designs on a unified probability scale, we used O’Hagan’s two-stratum conjugate Bayesian predictive probability of success (PPoS, or assurance) framework^19^. Assurance integrates frequentist phase III power over the joint Gaussian posterior of all-comer and continuous interaction effects (*τ*_all_, *β*_int_) under shared prior covariance Σ_0_ = diag(0.15^2^, 0.12^2^), mapped linearly to all-comer and biomarker-positive effects (*τ*_all_, *τ*_+_) at positivity fraction *q* = 0.35. Under O’Hagan’s assurance elicitation^19^ on the binary risk-difference scale (*σ*_Y_^2^ = 0.22), Σ_0_ specifies a weakly informative clinical-effect prior (≈ ±29 percentage-point 95% range overall, equivalent to 4*σ*_Y_^2^/0.15^2^ ≈ 39 prior patients) so observed trial data dominate as accrual grows (Supplementary Note 2). In PRIMER-IPD, covariate-adjusted linear interaction regression^42,43^ (adjusting for the out-of-fold biomarker score and baseline prognostic score) updated the posterior on phase II IPD. Whereas the European Medicines Agency’s 2022 PROCOVA opinion^43^ qualifies historical prognostic-score adjustment for continuous endpoints, we apply the same linear prognostic covariate adjustment principle^42^ on the risk-difference scale. In PRIMER-Ref on unprofiled ClinicalTrials.gov protocols, conjugate updating combined protocol-parsed pre-phase III clinical evidence (effect size, sample size, endpoint concordance, and comparator hurdle) with reference-locked responder prevalence *q*_eff_(*X*_ref_) and comparator co-expression *ρ*_ctrl_(*X*_ref_) (Supplementary Notes 1 and 2). Whereas *n*_0_ = 300 calibrated exploratory phase II discovery (80% power, one-sided *α* = 0.10), confirmatory phase III variance followed International Council for Harmonisation (ICH) E9 registration conventions (90% power, two-sided *α* = 0.05). Under PRIMER-Ref’s 50.0% Bayesian equipoise prior for therapies already advancing in pivotal phase III (at minimal clinically important difference *d*_MCID_ = 0.25), this sets *N*_des_ = 672.5 (with post-cutoff discrimination invariant across *N*_des_ ∈ [300, 850]; Supplementary Note 2). For screening sample size *N*_screen_ with predictive *Z*-statistic mean *μ*_Z_ and covariance Σ_Z_, univariate enriched assurance and Maurer–Bretz co-primary assurance^20,21^ (*α*_all_ = 0.020, *α*_+_ = 0.005, full *α*-recycling) follow in closed form:

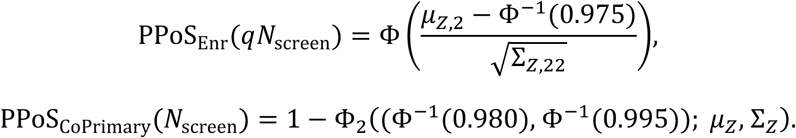

Decision boundaries reflected the clinical evidence available at each development stage (Fig. 4a versus Fig. 5d; Supplementary Note 2). With phase II IPD under a zero-centered prior, resampling benchmarks stopped programs for futility when max(PPoS_CoPrimary_, PPoS_Enr_) < *γ*_go_(*n*_P2_, *N*_P3_), calibrated per design across 5,000 balanced global null simulations to a 20.0% false advancement rate. For the 38-comparison unsplit landscape at *N*_screen_ = 300, we applied a shared null-calibrated reference gate (23.6%, calibrated at representative *n*_P2_ = 114, *N*_screen_ = 189). Advancing candidates selected biomarker-enriched enrollment whenever PPoS_Enr_ > PPoS_CoPrimary_ with positive subgroup contrast, and graphical co-primary testing otherwise. Conversely, on unprofiled ClinicalTrials.gov phase III protocols under PRIMER-Ref’s 50.0% Bayesian equipoise prior, PRIMER-Ref selected graphical co-primary testing whenever PPoS_All_ ≥ 50.0%, consistent with FDA Enrichment Guidance on retaining biomarker-negative patients when lack of benefit is uncertain and pre-specifying co-primary alpha allocation^17^. It recommended biomarker-enriched enrollment when PPoS_All_ < 50.0% and PPoS_Enr_ ≥ 50.0%, and flagged futility-stop risk when both fell below 50.0%.

We evaluated phase II assurance routing across four empirical and simulation benchmarks (Fig. 4a–d and Supplementary Table 6). First, we routed all 38 unsplit phase II comparisons at *N*_screen_ = 300 across PRIMER-IPD, PRIMER-Ref, and the orthogonalized R-learner and compared phase II recommendations against published subsequent confirmatory trial primary outcomes and regulatory approvals (trial-by-trial source references in Supplementary Note 3 and Supplementary Table 6A). Second, we ran a 25-replication resampling benchmark across 13 programs under identical prognostic covariate adjustment (Supplementary Tables 6B,C). This benchmark combined three same-drug phase II to phase III pairs (I-SPY 2 to BrighTNess, GLARIUS to AVAglio, and ARTE to AVAglio; subsampling min(200, ⌊0.85*N*_P2_⌋)) with disjoint splits of 10 unpaired phase II cohorts (*N* ≥ 140). Discovery splits used four-fold cross-fitting, swept from *N* ≥ 100 to *N* ≥ 240. Third, across 100 disjoint stratified discovery splits in all 8 phase II comparisons (ATE_all_ ≥ +10%) with negative initial PRIMER-Ref contrasts (ΔATE_PRIMER-Ref_ < 0%), we quantified protection against erroneous subgroup restriction (Supplementary Table 6D). Fourth, we simulated 10,000 synthetic global null phase III trials (*n* = 300, *Y* ⊥ *T*) to verify empirical one-sided family-wise error rate (FWER) control.

### ClinicalTrials.gov protocol curation, post-cutoff 2026 adjudication, and prospective preregistration

To evaluate PRIMER-Ref on phase III superiority protocols after Anthropic Claude Fable 5.2’s June 2026 training knowledge cutoff, we queried ClinicalTrials.gov APIv2 (https://clinicaltrials.gov/api/v2/studies) across oncology, autoimmune and respiratory disease, cardiometabolic and cardiovascular disease, neurology and neuromuscular disease, and endocrine and rare genetic disease. Eligible protocols satisfied six uniform phase III inclusion criteria (Supplementary Note 1). Specifically, studies had to be registered phase III interventional randomized parallel-group trials (excluding seamless phase I/II or phase II/III designs) with planned or actual enrollment *N* ≥ 50. Interventions were restricted to molecularly targeted pharmacologic drugs or biologics, excluding vaccines, viral vectors, gene editing, cell therapies, dietary supplements, local pain or cosmetic topicals, and standalone maintenance extensions. Protocols also required a superiority primary hypothesis (excluding non-inferiority, equivalence, bioequivalence, and step-down designs) and a direct clinical efficacy primary endpoint (survival, clinical events, validated symptom or function scales, pathologic response, or obesity weight loss). Finally, every protocol required an anatomically matched human baseline disease tissue cohort in our 57-atlas bank.

Cross-referencing eligible registrations against FDA and European Medicines Agency filings, US Securities and Exchange Commission (SEC) EDGAR Form 8-K/6-K disclosures, peer-reviewed publications, and medical congress reports from July 1 to November 21, 2026 identified 109 completed pivotal phase III superiority readouts. Pre-evaluation canary screening excluded NCT04860960 (TransportNPC) because the LLM recalled its June 2025 interim continuation notice, leaving 108 outcome-blinded post-cutoff readouts (79,693 participants: 80 positive and 28 negative or halted; outcome recall 0 of 108; Supplementary Table 7). Two independent adjudication passes verified every outcome strictly against the registered primary endpoint^22^. Co-primary trials had to achieve statistical significance on all co-primary endpoints, mixed multi-primary disclosures were excluded during eligibility review, and secondary or subgroup claims after a missed primary endpoint were adjudicated as primary endpoint failures. We evaluated binary readout predictions using area under the precision-recall curve (AUPRC; 1,000-bootstrap 95% CI)^52^ and area under the receiver operating characteristic curve (AUROC; 1,000-bootstrap 95% CI and two-sided Mann–Whitney *U* test). Calibration and routing were assessed using Brier scores, exact Clopper–Pearson 95% binomial CIs across quartiles, and two-sided Pearson chi-square tests.

Applying the identical six eligibility criteria to ongoing blinded trials with completed accrual and zero public readouts or posted results as of November 21, 2026 (estimated primary completion September 2026 to December 2028) yielded 207 ongoing phase III trials (225,329 planned participants; Supplementary Table 8). Triple-source auditing across ClinicalTrials.gov, PubMed, and SEC EDGAR confirmed blinded status and excluded NCT06834347 (CEREN-1) and NCT06834360 (CEREN-2) after Q2/Q3 2026 discontinuation filings. We scored all 315 protocols from identifier-scrubbed ClinicalTrials.gov APIv2 registration records stripped of results fields (Supplementary Note 1). Locked prospective predictions for the 207 ongoing phase III trials were cryptographically sealed on November 25, 2026 with SHA-256 file digests 2d8932b447af62a7f60b12b546feae9bc82b02b61b0035f4d757b1075a69563f for the tabular census and 3c1b76905c547ee9b2bcbe7ddbbc99f549b95b4118db7bdfd5e614562b34f1a7 for the JSON registry (Supplementary Note 4).

## Data availability

Open-access molecular clinical trial cohorts and human baseline reference tissue atlases were obtained from Cancer Research Institute iAtlas (IMmotion150^6^), published clinical trial supplements (CheckMate 025^36^ and JAVELIN Renal 101^31^), and NCBI GEO. Evaluated GEO trial series comprised GSE194040, GSE173839, GSE164458, GSE41998, GSE66305, GSE130786, GSE114403, GSE21997, GSE48905, GSE313035, GSE72951, GSE149921, GSE150612, GSE154041, GSE217351, GSE192861, GSE130588, GSE121827, GSE124284, GSE85531, GSE112594, GSE118657, GSE125966, GSE167977, GSE140082, GSE206285, GSE84010, GSE198269, GSE19784, GSE107850, GSE9782, GSE6861, GSE50948, GSE117239, GSE117468, GSE106878, and GSE119220. Participant-level datasets analyzed under controlled data use agreements came from Immune Tolerance Network (ITN) TrialShare (ITN027AI, ITN035AI) and National Institute of Allergy and Infectious Diseases (NIAID) ImmPort (SDY823, SDY1903). Repository terms prohibit public redistribution of these controlled-access files, which investigators can request directly from ITN TrialShare (https://www.itntrialshare.org) and NIAID ImmPort (https://www.immport.org). The 57-cohort human reference tissue manifest, reconciled cohort registries, scrubbed ClinicalTrials.gov protocol records, and the SHA-256 preregistered 207-trial ongoing phase III census are provided in Supplementary Tables 1 to 8 and the accompanying reproducibility archive.

## Code availability

An installable open-source Python software package and command-line interface implementing PRIMER-Ref, PRIMER-IPD, the privacy-preserving *k* ≥ 5 local sandbox, and closed-form two-stratum conjugate Bayesian phase III assurance is provided in the accompanying PRIMER software archive. A self-contained replication package containing end-to-end evaluation scripts, cross-fitted causal machine learning baselines, figure and Supplementary Table generators, all 375 sandbox verification logs, and standalone verification tests reproducing all empirical results is provided with the submission and will be available upon publication.

## Ethics and regulatory oversight

This study performed secondary computational analyses of de-identified human clinical trial datasets and publicly registered clinical trial protocols. All underlying clinical trials were conducted with institutional review board or independent ethics committee approval and written informed participant consent as reported in their primary publications. Controlled-access cohorts were analyzed in compliance with their respective data use agreements.

## Large language model use disclosure

LLMs were evaluated as core scientific components of the PRIMER blinded biological module and protocol parameter parser in stateless, zero-browsing single-turn calls. Evaluated LLMs comprised Anthropic Claude Fable 5.2 (primary model), Claude Opus 5.5, Google Gemini 4 Neon, Google Gemini 4 Carbon, OpenAI GPT-6.2 Sol, and OpenAI GPT-6.2 Astra. Prompt hashes and cached outputs are archived in the project repository. AI-assisted coding and manuscript formatting tools were used during software verification and document preparation; all data curation, statistical code, quantitative results, and manuscript text were audited and verified by the authors, who take full responsibility for the work.

## Author contributions

C.W. conceived the study, curated the datasets, developed the PRIMER framework and software, performed all analyses, generated the figures, and wrote the first version of the manuscript. J.X., Y.Z., and L.L. provided input on statistical, meta-analytic, and machine learning evaluation. X.S., J.Z., Y.Y., and S.K. provided input on Bayesian trial design, clinical interpretation, and overall study design, which greatly improved the quality of the work. All authors contributed to the interpretation of the results, revised the manuscript, and approved the final version.

## References

1. Wong, C. H., Siah, K. W. & Lo, A. W. Estimation of clinical trial success rates and related parameters. Biostatistics 20, 273–286 (2019).

2. Harrison, R. K. Phase II and phase III failures: 2013–2015. Nat. Rev. Drug Discov. 15, 817–818 (2016).

3. Hay, M., Thomas, D. W., Craighead, J. L., Economides, C. & Rosenthal, J. Clinical development success rates for investigational drugs. Nat. Biotechnol. 32, 40–51 (2014).

4. Freidlin, B. & Korn, E. L. Biomarker enrichment strategies: matching trial design to biomarker credentials. Nat. Rev. Clin. Oncol. 11, 81–90 (2014).

5. Simon, R. & Maitournam, A. Evaluating the efficiency of targeted designs for randomized clinical trials. Clin. Cancer Res. 10, 6759–6763 (2004).

6. McDermott, D. F. et al. Clinical activity and molecular correlates of response to atezolizumab alone or in combination with bevacizumab versus sunitinib in renal cell carcinoma. Nat. Med. 24, 749–757 (2018).

7. Brookes, S. T. et al. Subgroup analyses in randomized trials: risks of subgroup-specific analyses; power and sample size for the interaction test. J. Clin. Epidemiol. 57, 229–236 (2004).

8. Gelman, A., Hill, J. & Vehtari, A. Regression and Other Stories Ch. 16 (Cambridge Univ. Press, 2020).

9. Nie, X. & Wager, S. Quasi-oracle estimation of heterogeneous treatment effects. Biometrika 108, 299–319 (2021).

10. Wager, S. & Athey, S. Estimation and inference of heterogeneous treatment effects using random forests. J. Am. Stat. Assoc. 113, 1228–1242 (2018).

11. Chernozhukov, V. et al. Double/debiased machine learning for treatment and structural parameters. Econom. J. 21, C1–C68 (2018).

12. Lipkovich, I., Dmitrienko, A. & D’Agostino, R. B. Sr. Tutorial in biostatistics: data-driven subgroup identification and analysis in clinical trials. Stat. Med. 36, 136–196 (2017).

13. Nelson, M. R. et al. The support of human genetic evidence for approved drug indications. Nat. Genet. 47, 856–860 (2015).

14. Singhal, K. et al. Large language models encode clinical knowledge. Nature 620, 172–180 (2023).

15. Thirunavukarasu, A. J. et al. Large language models in medicine. Nat. Med. 29, 1930–1940 (2023).

16. International Council for Harmonisation. ICH Harmonised Tripartite Guideline: Statistical Principles for Clinical Trials E9 (ICH, 1998).

17. US Food and Drug Administration. Enrichment Strategies for Clinical Trials to Support Determination of Effectiveness of Human Drugs and Biological Products: Guidance for Industry (FDA, 2019).

18. Sweeney, L. *k*-anonymity: a model for protecting privacy. Int. J. Uncertain. Fuzziness Knowl.-Based Syst. 10, 557–570 (2002).

19. O’Hagan, A., Stevens, J. W. & Campbell, M. J. Assurance in clinical trial design. Pharm. Stat. 4, 187–201 (2005).

20. Maurer, W. & Bretz, F. Memory and other properties of multiple test procedures generated by entangled graphs. Stat. Med. 32, 1739–1753 (2013).

21. Bretz, F., Maurer, W., Brannath, W. & Posch, M. A graphical approach to sequentially rejective multiple test procedures. Stat. Med. 28, 586–604 (2009).

22. Boutron, I., Dutton, S., Ravaud, P. & Altman, D. G. Reporting and interpretation of randomized controlled trials with statistically nonsignificant results for primary outcomes. JAMA 303, 2058–2064 (2010).

23. Seal, R. L., et al. Genenames.org: the HGNC resources in 2023. Nucleic Acids Res. 51, D1003–D1009 (2023).

24. DerSimonian, R. & Laird, N. Meta-analysis in clinical trials. Control. Clin. Trials 7, 177–188 (1986).

25. Konstantopoulos, S. Fixed effects and variance components estimation in three-level meta-analysis. Res. Synth. Methods 2, 61–76 (2011).

26. Horak, C. E. et al. Biomarker analysis of neoadjuvant doxorubicin/cyclophosphamide followed by ixabepilone or paclitaxel in early-stage breast cancer. Clin. Cancer Res. 19, 1587–1595 (2013).

27. Taal, W. et al. Single-agent bevacizumab or lomustine versus a combination of bevacizumab plus lomustine in patients with recurrent glioblastoma (BELOB trial): a randomised controlled phase 2 trial. Lancet Oncol. 15, 943–953 (2014).

28. Wirsching, H.-G. et al. Bevacizumab plus hypofractionated radiotherapy versus radiotherapy alone in elderly patients with glioblastoma: the randomized, open-label, phase II ARTE trial. Ann. Oncol. 29, 1423–1430 (2018).

29. Guttman-Yassky, E. et al. Dupilumab progressively improves systemic and cutaneous abnormalities in patients with atopic dermatitis. J. Allergy Clin. Immunol. 143, 155–172 (2019).

30. Wolf, D. M. et al. Redefining breast cancer subtypes to guide treatment prioritization and maximize response: predictive biomarkers across 10 cancer therapies. Cancer Cell 40, 609–623 (2022).

31. Motzer, R. J. et al. Avelumab plus axitinib versus sunitinib in advanced renal cell carcinoma: biomarker analysis of the phase 3 JAVELIN Renal 101 trial. Nat. Med. 26, 1733–1741 (2020).

32. Jackson, D. J. et al. Mepolizumab for urban children with exacerbation-prone eosinophilic asthma in the USA (MUPPITS-2): a randomised, double-blind, placebo-controlled, parallel-group trial. Lancet 400, 502–511 (2022).

33. Loibl, S. et al. Addition of the PARP inhibitor veliparib plus carboplatin or carboplatin alone to standard neoadjuvant chemotherapy in triple-negative breast cancer (BrighTNess): a randomised, phase 3 trial. Lancet Oncol. 19, 497–509 (2018).

34. Herrlinger, U. et al. Bevacizumab plus irinotecan versus temozolomide in newly diagnosed *O*^6^-methylguanine-DNA methyltransferase nonmethylated glioblastoma: the randomized GLARIUS trial. J. Clin. Oncol. 34, 1611–1619 (2016).

35. Chinot, O. L. et al. Bevacizumab plus radiotherapy–temozolomide for newly diagnosed glioblastoma. N. Engl. J. Med. 370, 709–722 (2014).

36. Braun, D. A. et al. Interplay of somatic alterations and immune infiltration modulates response to PD-1 blockade in advanced clear cell renal cell carcinoma. Nat. Med. 26, 909–918 (2020).

37. Perren, T. J. et al. A phase 3 trial of bevacizumab in ovarian cancer. N. Engl. J. Med. 365, 2484–2496 (2011).

38. van Rossum, A. G. J. et al. Adjuvant dose-dense doxorubicin-cyclophosphamide versus docetaxel-doxorubicin-cyclophosphamide for high-risk breast cancer: first results of the randomised MATADOR trial (BOOG 2004-04). Eur. J. Cancer 102, 40–48 (2018).

39. Vitolo, U. et al. Obinutuzumab or rituximab plus cyclophosphamide, doxorubicin, vincristine, and prednisone in previously untreated diffuse large B-cell lymphoma. J. Clin. Oncol. 35, 3529–3537 (2017).

40. Barrett, T. et al. NCBI GEO: archive for functional genomics data sets – update. Nucleic Acids Res. 41, D991–D995 (2013).

41. Guarneri, V. et al. Preoperative chemotherapy plus trastuzumab, lapatinib, or both in human epidermal growth factor receptor 2-positive operable breast cancer: results of the randomized phase II CHER-LOB study. J. Clin. Oncol. 30, 1989–1995 (2012).

42. Lin, W. Agnostic notes on regression adjustments to experimental data: reexamining Freedman’s critique. Ann. Appl. Stat. 7, 295–318 (2013).

43. European Medicines Agency. Qualification Opinion for Prognostic Covariate Adjustment (PROCOVA) (EMA, 2022).

44. Yardley, D. A. et al. TITAN: phase III study of doxorubicin/cyclophosphamide followed by ixabepilone or paclitaxel in early-stage triple-negative breast cancer. Breast Cancer Res. Treat. 164, 649–658 (2017).

45. Wick, W. et al. Lomustine and bevacizumab in progressive glioblastoma. N. Engl. J. Med. 377, 1954–1963 (2017).

46. Hurvitz, S. A. et al. Pathologic and molecular responses to neoadjuvant trastuzumab and/or lapatinib from a phase II randomized trial in HER2-positive breast cancer (TRIO-US B07). Nat. Commun. 11, 5824 (2020).

47. Hurvitz, S. A. et al. Neoadjuvant trastuzumab, pertuzumab, and chemotherapy versus trastuzumab emtansine plus pertuzumab in patients with HER2-positive breast cancer (KRISTINE): a randomised, open-label, multicentre, phase 3 trial. Lancet Oncol. 19, 115–126 (2018).

48. Rini, B. I. et al. Atezolizumab plus bevacizumab versus sunitinib in patients with previously untreated metastatic renal cell carcinoma (IMmotion151): a multicentre, open-label, phase 3, randomised controlled trial. Lancet 393, 2404–2415 (2019).

49. Ortega, H. G. et al. Mepolizumab treatment in patients with severe eosinophilic asthma. N. Engl. J. Med. 371, 1198–1207 (2014).

50. Schmid, P. et al. Pembrolizumab for early triple-negative breast cancer. N. Engl. J. Med. 382, 810–821 (2020).

51. Simpson, E. L. et al. Two phase 3 trials of dupilumab versus placebo in atopic dermatitis. N. Engl. J. Med. 375, 2335–2348 (2016).

52. Saito, T. & Rehmsmeier, M. The precision-recall plot is more informative than the ROC plot when evaluating binary classifiers on imbalanced datasets. PLoS ONE 10, e0118432 (2015).

53. van Rhee, F. et al. Siltuximab for multicentric Castleman’s disease: a randomised, double-blind, placebo-controlled trial. Lancet Oncol. 15, 966–974 (2014).

54. Pierson, S. K. et al. CXCL13 is a predictive biomarker in idiopathic multicentric Castleman disease. Nat. Commun. 13, 7236 (2022).

55. Sands, B. E. et al. Ustekinumab as induction and maintenance therapy for ulcerative colitis. N. Engl. J. Med. 381, 1201–1214 (2019).

56. Griffiths, C. E. M. et al. Comparison of ustekinumab and etanercept for moderate-to-severe psoriasis. N. Engl. J. Med. 362, 118–128 (2010).

57. Lebwohl, M. et al. Phase 3 studies comparing brodalumab with ustekinumab in psoriasis. N. Engl. J. Med. 373, 1318–1328 (2015).

58. Pescovitz, M. D., et al. Rituximab, B-lymphocyte depletion, and preservation of beta-cell function. N. Engl. J. Med. 361, 2143–2152 (2009).

59. Orban, T. et al. Co-stimulation modulation with abatacept in patients with recent-onset type 1 diabetes: a randomised, double-blind, placebo-controlled trial. Lancet 378, 412–419 (2011).

60. Herold, K. C. et al. Teplizumab (anti-CD3 mAb) treatment preserves C-peptide responses in patients with new-onset type 1 diabetes in a randomized controlled trial: metabolic and immunologic features at baseline identify a subgroup of responders. Diabetes 62, 3766–3774 (2013).

61. St. Clair, E. W. et al. Clinical efficacy and safety of baminercept, a lymphotoxin β receptor fusion protein, in primary Sjögren’s syndrome: results from a phase II randomized, double-blind, placebo-controlled trial. Arthritis Rheumatol. 70, 1470–1480 (2018).

62. Khoury, S. J. et al. ACCLAIM: a randomized trial of abatacept (CTLA4-Ig) for relapsing-remitting multiple sclerosis. Mult. Scler. 23, 686–695 (2017).

63. Muscedere, J. et al. Prevention of nosocomial infections in critically ill patients with lactoferrin: a randomized, double-blind, placebo-controlled study. Crit. Care Med. 46, 1450–1456 (2018).

64. Sprung, C. L. et al. Hydrocortisone therapy for patients with septic shock. N. Engl. J. Med. 358, 111–124 (2008).

65. Hoerl, A. E. & Kennard, R. W. Ridge regression: biased estimation for nonorthogonal problems. Technometrics 12, 55–67 (1970).

66. Künzel, S. R., Sekhon, J. S., Bickel, P. J. & Yu, B. Metalearners for estimating heterogeneous treatment effects using machine learning. Proc. Natl Acad. Sci. USA 116, 4156–4165 (2019).

67. Kennedy, E. H. Towards optimal doubly robust estimation of heterogeneous causal effects. Electron. J. Stat. 17, 3008–3049 (2023).

68. Tibshirani, R. Regression shrinkage and selection via the lasso. J. R. Stat. Soc. B 58, 267–288 (1996).

69. Agresti, A. & Caffo, B. Simple and effective confidence intervals for proportions and differences of proportions result from adding two successes and two failures. Am. Stat. 54, 280–288 (2000).

70. Hartung, J. & Knapp, G. A refined method for the meta-analysis of controlled clinical trials with binary outcome. Stat. Med. 20, 3875–3889 (2001).

71. Sidik, K. & Jonkman, J. N. A simple confidence interval for meta-analysis. Stat. Med. 21, 3153–3159 (2002).

72. Pustejovsky, J. E. & Tipton, E. Small-sample methods for cluster-robust variance estimation and hypothesis testing in fixed effects models. J. Bus. Econ. Stat. 36, 672–683 (2018).

73. Grambsch, P. M. & Therneau, T. M. Proportional hazards tests and diagnostics based on weighted residuals. Biometrika 81, 515–526 (1994).

