## Supplementary Information for "Large language model priors guide patient selection and phase III trial decisions"

#### Contents


1. **Supplementary Note 1:** Parallel operating workflows (PRIMER-Ref and PRIMER-IPD), pre-specified cohort curation, 57-atlas reference bank, blinded protocol prompts, and privacy-preserving local sandbox
2. **Supplementary Note 2:** Analytical empirical Bayes calibration ($n_0 = 300$), cross-fitted causal machine learning baselines, dependence-aware meta-analysis, and unified Bayesian phase III assurance
3. **Supplementary Note 3:** Extended confirmatory survival analyses, operational audits, routing sensitivity, and cross-family LLM replication
4. **Supplementary Note 4:** Cryptographic SHA-256 pre-registration and prospective subgroup verification protocol (207 ongoing phase III trials)
5. **Guide to Supplementary Tables 1 to 8:** Scientific scope and worksheet organization for *PRIMER_Nature_Medicine_Supplementary_Tables.xlsx*
6. **Supplementary References:** Clinical trial, molecular-dataset, methodological, genomic, privacy, and regulatory references cited in Supplementary Notes 1 to 4

### Supplementary Note 1: Parallel operating workflows, pre-specified cohort curation, 57-atlas reference bank, blinded protocol prompts, and privacy-preserving local sandbox

#### 1.1 Mathematical specification of PRIMER-Ref single-biopsy standardization, variance filtering, and reference dilution summaries

Clinical trial teams often need to lock a molecular patient-selection rule before randomized trial biopsies exist, or refine that rule once early-phase clinical outcomes become available. PRIMER (Prospective Responder Inference and Molecular Enrichment for Randomized trials) supports both settings through two parallel workflows: PRIMER without trial data (PRIMER-Ref) and PRIMER with phase II data (PRIMER-IPD). Both workflows start from an outcome-blinded protocol prompt proposing official HUGO Gene Nomenclature Committee (HGNC) symbols[1] across positive target dependencies ($G_+$, weights $w_g > 0$) and negative resistance or comparator modules ($G_-$, weights $w_g > 0$). The blinded prompt also records the primary molecular target $g^*$ and any active-comparator pathway set $G_{\mathrm{ctrl}}$.

Because a biologically plausible transcript cannot stratify clinical response if its expression barely varies in human disease tissue, PRIMER-Ref screens proposed modules on an unlabelled reference cohort before locking weights. Operating inside a $k$-anonymous ($k \geq 5$) local computing sandbox[2], PRIMER-Ref analyzes an anatomically matched human baseline disease tissue cohort $X_{\mathrm{ref}}$ from our 57-atlas bank or an internal biobank. Across all measured features in $X_{\mathrm{ref}}$, the sandbox computes between-sample standard deviations and retains the set $H_{20}$ at or above the 20th variance percentile. Preserving measured primary drug targets defines variance-screened modules $\tilde{G}_+ = (G_+ \cap H_{20}) \cup (\{g^*\} \cap G_+)$ and $\tilde{G}_- = G_- \cap H_{20}$, reverting to measured $G_+$ or $G_-$ only if an intersection is empty.

Prospective trial enrollment requires scoring a single incoming patient biopsy ($n = 1$) without waiting to batch-normalize across future trial participants. To remove assay location and scale shifts under single-biopsy deployment, PRIMER-Ref standardizes each profile $x_i$ strictly against locked moments from $X_{\mathrm{ref}}$:

- **Whole-transcriptome assays ($P_i \geq 1,000$ measured features):** Each biopsy $x_i$ undergoes within-biopsy rank-normal transformation $\tilde{x}_{ig} = \Phi^{-1}(\mathrm{rank}_g(x_i)/(P_i + 1))$ using average ranks for ties, followed by gene-wise standardization $z_{ig} = (\tilde{x}_{ig} - \hat{\mu}_{\mathrm{ref},g})/(\hat{\sigma}_{\mathrm{ref},g} + 10^{-8})$ against locked reference rank-normal moments $(\hat{\mu}_{\mathrm{ref},g}, \hat{\sigma}_{\mathrm{ref},g})$ on $X_{\mathrm{ref}}$.
- **Targeted panels ($P_i < 1,000$ features) and pre-standardized matrices:** Prospective single-biopsy scoring standardizes features against locked raw reference moments $(\hat{\mu}_{\mathrm{raw,ref},g}, \hat{\sigma}_{\mathrm{raw,ref},g})$ from $X_{\mathrm{ref}}$, whereas retrospective trial benchmarks reporting cohort-normalized targeted arrays use within-cohort Z-scores while retaining $H_{20}$ filtering from $X_{\mathrm{ref}}$.

Subtracting weighted resistance expression from weighted target expression and standardizing strictly against the locked reference score mean $\hat{\mu}_{S,\mathrm{ref}}$ and standard deviation $\hat{\sigma}_{S,\mathrm{ref}}$ yields the continuous responder score and 65th-percentile companion diagnostic (CDx) cutoff on $X_{\mathrm{ref}}$:

$$S_{\mathrm{Prior}}(x_i) = \frac{1}{\hat{\sigma}_{S,\mathrm{ref}}}\left[\left(\frac{\sum_{g\in\tilde{G}_+} w_g\, z_{ig}}{\sum_{g\in\tilde{G}_+} w_g} - \frac{\sum_{g\in\tilde{G}_-} w_g\, z_{ig}}{\sum_{g\in\tilde{G}_-} w_g}\right) - \hat{\mu}_{S,\mathrm{ref}}\right],$$

$$\tau_{\mathrm{CDx}} = \hat{Q}_{0.65}\big(S_{\mathrm{Prior}}(X_{\mathrm{ref}})\big).$$

Because $\hat{\mu}_{\mathrm{ref},g}$, $\hat{\sigma}_{\mathrm{ref},g}$, $\hat{\mu}_{S,\mathrm{ref}}$, $\hat{\sigma}_{S,\mathrm{ref}}$, and $\tau_{\mathrm{CDx}}$ depend exclusively on $X_{\mathrm{ref}}$, scoring an individual biopsy ($n = 1$) yields the exact same continuous score and binary responder classification as scoring that patient inside a full cohort. When no external tissue atlas matches a custom targeted panel, sequential run-in normalization locks gene moments and $\tau_{\mathrm{CDx}}$ on the first $n_{\mathrm{ref}} = \min(40, \lfloor 0.35N \rfloor)$ unlabelled trial enrollees before scoring subsequent patients one by one without lookahead (Supplementary Table 5B).

When evaluating an unprofiled phase III protocol registered on ClinicalTrials.gov, PRIMER-Ref uses the matched baseline disease reference atlas $X_{\mathrm{ref}}$ to estimate pathway prevalence in the eligible clinical population before trial biopsies exist. Across measured candidate genes, the sandbox computes atlas Z-scores $Z_{\mathrm{at},g}(x) = (X_{\mathrm{ref},g}(x) - \hat{\mu}_{\mathrm{at},g})/(\hat{\sigma}_{\mathrm{at},g} + 10^{-8})$ and locks the 65th-percentile threshold $\tau_{\mathrm{CDx}} = \hat{Q}_{0.65}(S_{\mathrm{at}}(X_{\mathrm{ref}}))$ of the module contrast (setting the second term to zero if $G_- = \emptyset$):

$$S_{\mathrm{at}}(x) = \frac{\sum_{g\in G_+} w_g\, Z_{\mathrm{at},g}(x)}{\sqrt{|G_+|}} - \frac{\sum_{g\in G_-} w_g\, Z_{\mathrm{at},g}(x)}{\sqrt{|G_-|}}.$$

If the protocol specifies a baseline molecular eligibility gate on biomarker transcript $g_{\mathrm{elig}}$ at empirical quantile $q_{\mathrm{elig}} \in [0.25, 0.75]$, the sandbox restricts $X_{\mathrm{ref}}$ to the eligible subcohort $X_{\mathrm{elig}}$ satisfying $X_{\mathrm{ref},g_{\mathrm{elig}}}(x) \geq \hat{Q}_{q_{\mathrm{elig}}}(X_{\mathrm{ref},g_{\mathrm{elig}}})$ for upper-tail gating (or $\leq \hat{Q}_{q_{\mathrm{elig}}}$ for lower-tail gating). Whenever quantile restriction leaves fewer than 15 profiles, the 15 most extreme eligible samples are retained to preserve $k \geq 5$ aggregation; for unscreened protocols, $X_{\mathrm{elig}} = X_{\mathrm{ref}}$.

Unstratified phase III trials face responder dilution when only a minority of eligible patients express a coherent target module, or when active control therapy engages overlapping biology in the same patients. On $X_{\mathrm{elig}}$, let $q_{\mathrm{CDx}} = |X_{\mathrm{elig}}|^{-1} \sum_{x\in X_{\mathrm{elig}}} \mathbb{I}\,(S_{\mathrm{at}}(x) \geq \tau_{\mathrm{CDx}})$ denote threshold exceedance above $\tau_{\mathrm{CDx}}$, and let $\bar{r}_+$ denote the mean upper-triangular pairwise correlation across $G_+$. For each gene $g$ among the $P_{\mathrm{at}}$ measured atlas transcripts with sample median $m_g$ on $X_{\mathrm{elig}}$, let $\pi_g = P_{\mathrm{at}}^{-1} \sum_{h=1}^{P_{\mathrm{at}}} \mathbb{I}\,(m_h \leq m_g)$ denote its empirical median-expression percentile, giving mean target-module abundance $a_+ = |G_+|^{-1} \sum_{g\in G_+} \pi_g$. Defining $\mathrm{clip}(u, a, b) = \min(\max(u, a), b)$ and combining $(q_{\mathrm{CDx}}, a_+, \bar{r}_+)$ with protocol dilution factor $\delta_{\mathrm{dil}} \in [1.00, 1.75]$ and comparator hurdle $\rho_{\mathrm{soc}} \in [0.00, 0.85]$ gives intrinsic and effective responder prevalence and comparator co-expression overlap:

$$q_{\mathrm{pure}}(X_{\mathrm{ref}}) = \mathrm{clip}\left(0.28\, \frac{q_{\mathrm{CDx}}}{0.35} + 0.34\, a_+ + 0.38\, \mathrm{clip}(\bar{r}_+, -0.10, 0.60), 0.20, 0.92\right),$$

$$q_{\mathrm{eff}}(X_{\mathrm{ref}}) = \mathrm{clip}\left(\frac{q_{\mathrm{pure}}(X_{\mathrm{ref}})}{\max(\delta_{\mathrm{dil}}, 1.0)}, 0.15, 0.90\right),$$

$$\rho_{\mathrm{ctrl}}(X_{\mathrm{ref}}) = \mathrm{clip}\big(\rho_{\mathrm{soc}}\, (0.45 + 0.55\, r_{+,\mathrm{ctrl}}), 0.00, 0.85\big),$$

where $r_{+,\mathrm{ctrl}} = \max(0, \mathrm{Corr}(\bar{x}_{+}, \bar{x}_{\mathrm{ctrl}}))$ is the positive sample-level correlation between mean target-module expression $\bar{x}_{+}$ and mean comparator-module expression $\bar{x}_{\mathrm{ctrl}}$ across $X_{\mathrm{elig}}$ ($r_{+,\mathrm{ctrl}} = 0$ when $G_{\mathrm{ctrl}} = \emptyset$).

#### 1.2 Systematic repository screening, pre-specified eligibility criteria, and 57-atlas reference bank

Separating discovery cohorts strictly from confirmatory cohorts under uniform, pre-specified inclusion rules prevents circularity when evaluating clinical biomarkers and phase III trial decisions. We systematically screened National Center for Biotechnology Information Gene Expression Omnibus (NCBI GEO)[3], ArrayExpress, National Institute of Allergy and Infectious Diseases (NIAID) ImmPort, Immune Tolerance Network (ITN) TrialShare, Cancer Research Institute iAtlas, published trial supplements, and ClinicalTrials.gov APIv2.

The phase II discovery benchmark comprises 38 comparisons (3,025 unique participants across 24 shared-control clusters, 22 trials, and 11 diseases; $N = 30$ to $294$, median $N = 72$; Supplementary Table 1A). The disjoint confirmatory phase III validation set comprises 22 comparisons (5,341 unique participants across 18 trials; Supplementary Table 1B). Every molecular IPD cohort satisfied five symmetric inclusion criteria:

- **1. Registered parallel-group phase separation:** Discovery cohorts had to be registered phase II parallel-group randomized controlled trials (excluding phase I, seamless phase I/II or phase II/III, phase III, and phase IV studies), whereas confirmatory cohorts had to be registered phase III randomized trials. Non-randomized safety run-in participants (such as 16 lead-in biopsies GSM3753582 to GSM3753597 removed from TRIO-US B07[4]) and technical replicate arrays (deduplicated across BMS CA163-100[5] and MCD2001[6,7]) were excluded before analysis.
- **2. Patient-level clinical efficacy outcome:** Cohorts had to report individual clinical response, survival, or validated functional endpoints; datasets reporting only gene-expression surrogate signatures were excluded.
- **3. Molecularly targeted pharmacologic intervention:** Trials had to evaluate a defined drug or biologic rather than allergen extracts or autologous hematopoietic cell transplantation.
- **4. Pre-treatment baseline molecular profiling:** Biospecimens had to be collected before randomized treatment initiation and profiled by transcriptomics (microarray, RNA sequencing [RNA-seq], or NanoString) or SomaScan serum proteomics (MCD2001 siltuximab, GSE217351)[6,7].
- **5. Anatomical compartment concordance:** Biospecimens had to sample the primary anatomical site of disease pathology (tumor, mucosal, or lesional tissue for localized solid or epithelial disease; peripheral blood only for systemic hematologic, critical-care, or autoimmune indications). This requirement excluded peripheral blood leukocyte profiling in intracranial glioblastoma (GSE318645).

Trial and molecular-dataset publications indexed across all 38 phase II discovery comparisons (Supplementary Table 1A) spanned solid-tumor, respiratory, dermatologic, autoimmune, hematologic, and critical-care settings. Solid-tumor phase II trials comprised I-SPY 2[8,9], BMS CA163-100[5], CHER-LOB[10], TRIO-US B07[4], SWOG S0800[11], Madrid[12], NEWEST[13], IMmotion150[14], METIMMOX[15], BELOB[16], ARTE[17], GLARIUS[18], and REGOMA[19]. Non-oncology and hematologic phase II trials comprised MUPPITS-2[20], R668-AD-1307 dupilumab[21], TrialNet TN-05[22], TrialNet TN-09[23], AbATE[24], ASJ02[25], ACCLAIM[26], MCD2001[6,7], and PREVAIL[27]. Across the 22 independent confirmatory phase III comparisons (Supplementary Table 1B), solid-tumor trials comprised JAVELIN Renal 101[28], CheckMate 025[29], RANGE[30], MATADOR[31], BrighTNess[32], EORTC 10994/BIG 1-00[33], NOAH[34], ICON7[35], AVAglio[36], EORTC 22033-26033[37], and RESORCE[38]. Hematologic, autoimmune, and critical-care phase III trials comprised GOYA[39], HOVON-65/GMMG-HD4[40], APEX 039[41,42], UNIFI[43], AMAGINE[44], ACCEPT[45], and CORTICUS[46].

We next screened ClinicalTrials.gov APIv2 registrations for post-cutoff 2026 readouts (108 completed trials, 79,693 participants; July 1 to November 21, 2026) and ongoing blinded phase III trials (207 trials, 225,329 planned participants; September 2026 to December 2028). Both prospective cohorts satisfied six uniform phase III eligibility criteria, while pre-specified clinical exclusions accounted for 104 excluded candidate registrations:

- **1. Parallel-group phase III design and sample size ($N \geq 50$):** Studies had to be registered phase III parallel-group randomized trials with planned or actual enrollment $N \geq 50$. Screening excluded 23 seamless phase I/II or phase II/III registrations whose shared interim cohorts and adaptive arm selection blur the phase II to phase III transition, as well as 7 small studies enrolling fewer than 50 participants.

- **2. De novo pharmacologic drug or biologic regimen:** Interventions had to test systemic or target-organ pharmacologic drugs or biologics in a de novo randomized comparison. Screening excluded 34 trials of vaccines, viral vectors, gene-editing or live cell products, dietary supplements, or local surgical and pain topicals. It also excluded 3 active-drug run-in, randomized-withdrawal, or responder-maintenance rollover extensions (such as ESTUARY, NCT06407934), because pre-randomization clinical response selects for early drug tolerability and efficacy and alters the baseline causal responder estimand.

- **3. Superiority primary hypothesis:** Protocols had to test a superiority primary hypothesis, excluding 2 non-inferiority, equivalence, bioequivalence, or open-label background maintenance step-down trials (REIMAGINE 5 and ARRIVAL).

- **4. Direct clinical efficacy primary endpoint:** Primary endpoints had to measure survival, clinical events, pathologic response, obesity weight loss, or validated symptom and function scales, excluding 4 laboratory analyte threshold studies.

- **5. Registered primary endpoint adjudication and verified pre-readout blinding:** Post-cutoff outcomes were adjudicated in two independent passes strictly on the registered primary clinical efficacy endpoint[47], requiring significance across all co-primary endpoints. Secondary or subgroup claims after a missed primary endpoint (CARDIO-TTRansform [NCT04136171] and ENERGIZE [NCT03661320]) were adjudicated as primary endpoint failures. Blinding verification excluded 3 unblinded or discontinued registrations: TransportNPC (NCT04860960, June 2025 interim continuation notice recalled) and CEREN-1 and CEREN-2 (NCT06834347 and NCT06834360, Q2/Q3 2026 discontinuation filings).

- **6. Matched human baseline disease tissue reference atlas:** Every protocol required an anatomically and mechanistically matched baseline human disease tissue cohort in our 57-atlas bank, excluding 28 trials in indications without a public target-organ baseline transcriptomic atlas (such as migraine prevention). All 57 NCBI GEO reference atlases ($N = 18$ to $986$ samples; $11{,}201$ to $27{,}717$ HGNC symbols harmonized against official NCBI Gene human symbol annotations, including Entrez-rekeyed GSE16011 and GSE32591) had zero participant overlap with any evaluated clinical trial.

##### 1.3 Privacy-preserving local reference sandbox ($k \geq 5$) and verbatim blinded protocol prompts

Clinical institutions and trial sponsors rarely permit raw patient-level expression matrices to leave local firewalls, so PRIMER verifies candidate gene modules inside an isolated local sandbox that returns only aggregate tissue summaries. Before any verification check executes, static syntax-tree validation inspects the submitted expression query and blocks module imports, private attribute access, file or network input/output, and dynamic code execution. Clinical outcomes $Y$, treatment assignments $T$, and sample or patient identifiers are physically omitted from sandbox memory. Every query enforces a minimum subcohort size of $\max(15, 2k)$ with $k = 5$, suppresses nonzero missingness counts below 5 to enforce $k \geq 5$ anonymity, and returns only aggregate feature quantiles, variance percentiles, eigenvalue coherence, and composite score quantiles ($Q_{0.25}, Q_{0.50}, Q_{0.65}, Q_{0.75}$). Automated auditing across all 375 archived sandbox execution logs confirmed zero sample-identifier or participant-level disclosures.

All LLM queries ran in stateless, single-turn sessions with web browsing, shell execution, file readers, and external plugins disabled. Before every call, regular-expression prompt firewall checks blocked NCT, EudraCT, GSE, and GSM accessions, trial acronyms, investigator surnames, and outcome statistics. In the four verbatim prompt templates below (Templates A, B, C1, and C2), curly-braced field placeholders ($\{\ldots\}$) denote identifier-scrubbed protocol inputs populated after passing prompt-firewall checks:

#### Template A. Primary blinded protocol prompt (phase II and phase III molecular cohorts):

```
Design a locked pre-analysis biomarker scoring plan from the bare trial header below
BEFORE viewing any patient data.

BARE PROTOCOL HEADER (ZERO OUTCOME OR BIOMARKER HINTS):
- Indication: {indication_header}
- Experimental arm: {drug_header}
- Control arm: {ctrl_header}
- Primary endpoint: {endpoint_header}
- Baseline assay: {assay_header}

INSTRUCTIONS:
1. predictive_positive_genes (6 to 12 official HGNC symbols, weights 1.0 to 2.0): baseline
transcripts whose elevated expression mechanistically increases differential benefit of
Experimental over Control (Drug minus Control).
2. predictive_negative_genes (6 to 12 official HGNC symbols, weights 1.0 to 2.0): baseline
transcripts representing parallel bypass pathways, intrinsic target resistance, or states
favoring the Control arm over Experimental.
3. prognostic_positive_genes & prognostic_negative_genes (6 to 10 official HGNC symbols
each): treatment-invariant baseline prognosis on Control alone.

Return ONLY valid JSON with keys: mechanistic_rationale, predictive_positive_genes,
predictive_negative_genes, prognostic_positive_genes, prognostic_negative_genes.
```

#### Template B. Independently paraphrased blinded protocol prompt (prompt-sensitivity audit):

```
Specify baseline human HGNC transcript modules that govern differential clinical efficacy
prior to unmasking trial outcomes for the protocol below:
* Disease setting: {indication_header}
* Active intervention: {drug_header}
* Comparator regimen: {ctrl_header}
* Clinical endpoint: {endpoint_header}
* Tissue profiling platform: {assay_header}

Provide 6 to 12 predictive_positive_genes (sensitizing pathway dependencies) and 6 to 12
predictive_negative_genes (resistance or comparator-sufficient pathways), plus
prognostic_positive_genes and prognostic_negative_genes (weights 1.0 to 2.0).
Return ONLY valid JSON with keys: mechanistic_rationale, predictive_positive_genes,
predictive_negative_genes, prognostic_positive_genes, prognostic_negative_genes.
```

#### Template C1. ClinicalTrials.gov scrubbed protocol pathway module prompt (PRIMER-Ref):

```
[Prompt C1: Biopsy-Executable Pathway Modules]
You are PRIMER Stage 1, a blinded molecular pathway agent locking baseline transcriptomic
responder and resistance modules from trial protocol specifications alone.
BLINDED CLINICALTRIALS.GOV PROTOCOL SPECIFICATION: {scrubbed_protocol_fields}
TASK (Lock Biopsy-Executable Pathway Weights Only):
1. primary_target_gene: Single official HGNC symbol of the primary molecular target.
2. positive_weights: Dictionary of 6 to 8 official HGNC gene symbols -> positive weights
(0.6 to 2.0) encoding direct drug target(s) and required downstream pathway dependencies
in {compartment_clean}.
3. negative_weights: Dictionary of 6 to 8 official HGNC gene symbols -> positive weights
(0.6 to 2.0) encoding intrinsic bypass-resistance pathways, non-target disease-
heterogeneity drivers, or efflux/fibrotic escape mechanisms in {compartment_clean}.
4. comparator_weights: Dictionary of 0 to 6 official HGNC gene symbols -> positive weights
(0.6 to 2.0) encoding molecular targets/pathways directly engaged by an active comparator
or pathway-saturating background standard of care.
5. predicted_responder_subgroup: Falsifiable baseline molecular and clinical subgroup
predicted to achieve maximal differential treatment benefit.
```

#### Template C2. ClinicalTrials.gov scrubbed pre-phase III protocol parameter prompt (PRIMER-Ref):

```
[Prompt C2: Structured Pre-Phase-III Protocol Parameters]
You are PRIMER Stage 1's blinded pre-Phase-3 protocol and prior-evidence parameter parser.
BLINDED CLINICALTRIALS.GOV PROTOCOL SPECIFICATION: {scrubbed_protocol_fields}
TASK (Extract Structured Pre-Phase-3 Parameters Strictly From Pre-Phase-3 Human Clinical
Evidence & Protocol Design):
1. intrinsic_responder_d (float in [0.15, 0.95]): Standardized clinical effect size from
pre-Phase-3 human studies in pathway-active patients.
2. prior_phase2_n (integer in [20, 500]): Approximate sample size of supporting pre-Phase-
3 human clinical cohort.
3. endpoint_concordance_kappa (float in [0.35, 1.00]): Directness of translation between
pre-Phase-3 clinical evidence and this Phase 3 primary clinical endpoint.
4. unscreened_dilution_factor (float in [1.00, 1.75]): 1.00 when eligibility prospectively
selects for target pathway; 1.15 to 1.75 when enrolling unselected patients across a
heterogeneous condition.
5. comparator_hurdle (float in [0.00, 0.85]): Degree to which active comparator or
background therapy suppresses clinical events or engages overlapping pathways.
6. is_time_to_event (boolean), elig_biomarker_gene (HGNC symbol or null), elig_operator
('>=' or '<=' or null), elig_quantile (float in [0.25, 0.75] or null).
```

### Supplementary Note 2: Analytical empirical Bayes calibration ($n_0 = 300$), cross-fitted causal machine learning baselines, dependence-aware meta-analysis, and unified Bayesian phase III assurance

#### 2.1 Analytical derivation of $n_0 = 300$, phase II cohort prior anchor $\tilde{S}_{\mathrm{Prior}}(X)$, and phase II versus ICH E9 phase III power scaling

Detecting a treatment-by-biomarker interaction requires roughly four times as many randomized patients as detecting an overall main effect of the same size, explaining why unregularized subgroup discovery overfits typical phase II trials. Consider a 1:1 randomized exploratory phase II study with binary outcome variance $\sigma_Y^2 = p(1-p) \approx 0.22$. Standard exploratory phase II screening ($80\%$ power, one-sided $\alpha = 0.10$, treatment effect $\Delta \approx 24\%$) requires $n_{\mathrm{main}} = 4(\Phi^{-1}(0.90) + \Phi^{-1}(0.80))^2 \sigma_Y^2 / \Delta^2 \approx 68$ participants, matching our empirical phase II median ($N = 72$). Partitioning the cohort into a biomarker-positive fraction $q$ and a biomarker-negative fraction $1 - q$ inflates interaction variance relative to main-effect variance $\mathrm{Var}(\hat{\tau}_{\mathrm{all}}) \approx 4\sigma_Y^2 / n$:

$$\mathrm{Var}(\hat{\tau}_+ - \hat{\tau}_-) = \frac{4\sigma_Y^2}{nq} + \frac{4\sigma_Y^2}{n(1-q)} = \frac{4\sigma_Y^2}{n} \cdot \frac{1}{q(1-q)}.$$

Separating exploratory phase II shrinkage from confirmatory phase III registration power fixes both sample size constants analytically from first principles. At the pre-specified responder fraction $q = 0.35$, multiplying $n_{\mathrm{main}} \approx 68$ by the variance inflation factor $[0.35(1 - 0.35)]^{-1} = 4.40$ yields the empirical Bayes prior sample size constant $n_0 = 4.40 \times 68 \approx 300$ participants. By contrast, confirmatory phase III trials follow International Council for Harmonisation (ICH) E9 conventions[48] ($90\%$ power at two-sided $\alpha = 0.05$ for minimal clinically important difference $d_{\mathrm{MCID}} = 0.25$). That confirmatory benchmark gives $N_{\mathrm{des}} = 4(\Phi^{-1}(0.975) + \Phi^{-1}(0.90))^2 / d_{\mathrm{MCID}}^2 = 672.5$, so $n_0 = 300$ governs phase II shrinkage whereas $N_{\mathrm{des}} = 672.5$ sets phase III reference assurance precision.

When randomized phase II molecular IPD $(X, T, Y)$ are available, PRIMER-IPD decomposes pathway variation into the blinded biological prior and residual directions orthogonal to that prior so clinical outcomes adjust only what the prior missed. Evaluating the protocol-derived module contrast on baseline biopsies $X$ and standardizing across the phase II cohort to zero mean and unit variance defines the prior anchor $\tilde{S}_{\mathrm{Prior}}(X) = (S_{\mathrm{Prior}}(X) - \bar{S}_{\mathrm{Prior}}) / \hat{\sigma}_{S_{\mathrm{Prior}}}$. Inside five-fold $T \times Y$-stratified cross-fitting[49,50], let $F(X) \in \mathbb{R}^{n \times d_\phi}$ denote the training-fold-standardized matrix of $d_\phi$ measured candidate pathway transcripts ($\tilde{G}_+ \cup \tilde{G}_-$). On each training fold, Gram–Schmidt projection removes the prior direction via $F_\perp(X) = F(X) - \tilde{S}_{\mathrm{Prior}}(X)\,(\tilde{S}_{\mathrm{Prior}}^T F / \| \tilde{S}_{\mathrm{Prior}} \|_2^2)$, applying the training projection to held-out biopsies.

Shrinking orthogonal residual interactions toward zero with penalty proportional to $n_0$ anchors small phase II cohorts to the pathway prior while allowing larger cohorts to reweight or reverse discordant priors. Let $\tilde{T}_i = T_i - \bar{T}$ denote centered treatment and $\tilde{Y}_i = (Y_i - \frac{1}{2}\hat{m}(X_i) - \frac{1}{2}\bar{Y}) - \tilde{T}_i \hat{\tau}_{\mathrm{all}}$ denote prognostic-centered outcomes using in-fold $L_2$ ridge prognosis $\hat{m}(X_i)$ on the top 200 variable transcripts. Ridge regression[51] then estimates residual interaction weights $\hat{\beta}_{\perp}(n_0)$ under penalty $\lambda(n_0) = n_0\sqrt{d_{\phi}/10}\,\widehat{\mathrm{Var}}(\tilde{T})$:

$$S_{\text{PRIMER-IPD}}(x_i) = \mathrm{std}\left(\alpha_0 \tilde{S}_{\text{Prior}}(x_i) + F_{\perp}(x_i)^T \hat{\beta}_{\perp}(n_0)\right),$$

$$\hat{\beta}_{\perp}(n_0) = \left(W_{\perp}^T W_{\perp} + \lambda(n_0) I\right)^{-1} W_{\perp}^T \left(\tilde{Y} - \alpha_0 \tilde{T} \odot \tilde{S}_{\text{Prior}}\right),$$

where $W_{\perp} = \mathrm{diag}(\tilde{T})F_{\perp}$, $\odot$ denotes elementwise multiplication, $\mathrm{std}(\cdot)$ standardizes out-of-fold scores to zero mean and unit variance, and $\alpha_0 = 0.16$ sets the prior interaction scale. As $n/n_0 \rightarrow 0$ (or $n_0 \rightarrow \infty$), $\hat{\beta}_{\perp}(n_0) \rightarrow 0$ and $S_{\text{PRIMER-IPD}}(X)$ recovers $\tilde{S}_{\text{Prior}}(X)$ identically; as $n_0 \rightarrow 0$, it approaches the unregularized orthogonal residual R-learner. Under unequal randomization ($\bar{T} \neq 0.5$), effective sample size scaling replaces $n_0$ with $n_0(n/n_{\text{eff}})$, where $n_{\text{eff}} = 4n\bar{T}(1 - \bar{T})$.

#### 2.2 Mathematical specifications of cross-fitted causal machine learning and non-causal baselines

Benchmarking data-driven subgroup learners fairly on high-dimensional transcriptomes requires nesting feature screening, nuisance estimation, and hyperparameter selection strictly inside outer training folds so zero test-fold signal leaks into patient rankings. All causal and non-causal comparators ran under identical five-fold $T \times Y$-stratified outer cross-fitting[50] on raw expression matrices (training-fold size $n_{\text{tr}}$), retaining up to $p \leq 1{,}000$ variable transcripts standardized by training-fold moments and standardizing held-out predictions within each validation fold before 65th-percentile ranking:

- **Orthogonalized R-learner (primary causal baseline):** Following Nie and Wager[49], inner stratified cross-fitting ($K_{\text{in}} \leq 4$ folds) estimates out-of-fold baseline prognosis $\hat{m}(x_i) = \widehat{\mathbb{E}}[Y|X = x_i]$ via nested cross-validated ridge regression ($\alpha \in [10^0, 10^{5.5}]$, predictions clipped to $[-0.25, 1.25]$). With training-fold propensity $\hat{e} = \mathrm{clip}(\bar{T}, 0.10, 0.90)$, pseudo-outcomes $(Y_i - \hat{m}(x_i))/(T_i - \hat{e})$ are regressed on the top $1{,}000$ standardized transcripts via nested cross-validated ridge regression ($\alpha \in [10^1, 10^{6.5}]$). Weighting observations by $(T_i - \hat{e})^2$ minimizes the Robinson R-loss $\sum_i [(Y_i - \hat{m}(x_i)) - (T_i - \hat{e})\tau(x_i)]^2 + \alpha \parallel \beta \parallel_2^2$. Across the 21 active confirmatory phase III comparisons (where 15 of 18 trials lack a matched public phase II dataset), the identical five-fold within-trial cross-fitted R-learner served as the in-cohort data-driven comparator.

- **Counterfactual X-learner:** Following Künzel et al.[52], arm-specific outcome models $\hat{\mu}_1(x)$ and $\hat{\mu}_0(x)$ are fit by nested cross-validated ridge regression on treated and control training patients, producing imputed counterfactual differences $\tilde{D}_i^1 = Y_i - \hat{\mu}_0(x_i)$ for $T_i = 1$ and $\tilde{D}_i^0 = \hat{\mu}_1(x_i) - Y_i$ for $T_i = 0$. Second-stage ridge models $\hat{\tau}_1(x)$ and $\hat{\tau}_0(x)$ (fit on training-fold principal components when $p > 80$) combine via $\hat{\tau}(x) = \hat{e}\hat{\tau}_0(x) + (1 - \hat{e})\hat{\tau}_1(x)$.

- **Doubly robust AIPW learner:** Following Kennedy[53], inner stratified cross-fitting estimates arm-specific outcomes $\hat{\mu}_1(x_i)$ and $\hat{\mu}_0(x_i)$ to form clipped augmented inverse-probability-weighted pseudo-outcomes $\hat{\phi}_i = \hat{\mu}_1(x_i) - \hat{\mu}_0(x_i) + \frac{T_i - \hat{e}}{\hat{e}(1 - \hat{e})}(Y_i - \hat{\mu}_{T_i}(x_i)) \in [-3, 3]$, which are regressed onto training-fold transcripts via nested cross-validated ridge regression.

- **Honest causal forest with locally centered outcomes:** Using the Wager–Athey honest causal forest[54] on locally centered outcomes $Y_i - \widehat{m}(x_i)$, we fit 120 trees across the top 150 training-fold variable transcripts. Each tree draws an $80\%$ arm-stratified subsample split 50:50 into a structure sample for tree partitioning and a disjoint honest estimation sample populating leaf treatment effects.

- **Sparse $\boldsymbol{L_1}$ Lasso interaction and unsupervised PCA R-learner:** Sparse interaction regression fits nested cross-validated $L_1$-penalized Lasso[55] treatment-by-transcript interactions across the top $1{,}000$ training-fold transcripts. The unsupervised principal-component R-learner projects the top $1{,}000$ training-fold transcripts onto $k = \max(2, \min(18, p, \lfloor n_{\mathrm{tr}}/5 \rfloor))$ training-fold singular-value components before fitting the nested cross-validated ridge R-learner.

- **Non-causal clinical baselines:** Penalized drug arm outcome regression[51,56] fits five-fold cross-validated $L_2$ ridge regression exclusively on experimental-arm ($T_i = 1$) patients to rank held-out patients by predicted treated outcome, while single target expression ranks patients by the primary drug target transcript $g^*$.

#### 2.3 Dependence-aware three-level shared-control meta-analysis and variance formulations

In modest phase II strata where binary response proportions can approach $0\%$ or $100\%$, standard Wald variance formulas understate uncertainty and can inflate subgroup false positives. Within each comparison $k$ partitioned at its 65th percentile ($q = 0.35$, deterministic seeded tie-breaking), let $\hat{\tau}_{+,k}$ and $\hat{\tau}_{-,k}$ denote unpooled treatment-minus-control average treatment effects (ATEs) in biomarker-positive and biomarker-negative participants, defining responder contrast $\widehat{\Delta}_k = \hat{\tau}_{+,k} - \hat{\tau}_{-,k}$. For binary endpoints with $s_{g,a}$ responses among $n_{g,a}$ participants in stratum $g \in \{+,-\}$ and arm $a \in \{1,0\}$, dependence-aware models use Agresti–Caffo pseudo-count variances[57] (floored at $10^{-4}$):

$$\tilde{p}_{g,a} = \frac{s_{g,a} + 1}{n_{g,a} + 2},$$

$$v_{\mathrm{AC},k} = \sum_{g \in \{+,-\}} \sum_{a \in \{1,0\}} \frac{\tilde{p}_{g,a}(1 - \tilde{p}_{g,a})}{n_{g,a} + 2}.$$

Multi-arm platform trials evaluate multiple experimental regimens against a shared control group, inducing positive within-trial correlation across comparison-level contrasts. Because studies such as I-SPY 2, CHER-LOB, TRIO-US B07, BELOB, UNIFI, ACCEPT, and AMAGINE share control participants within a cluster $c$, we estimated the block-diagonal within-cluster sampling covariance matrix $V$ via a joint patient-level bootstrap ($B = 1{,}000$ replicates). Each bootstrap draw resamples shared control-arm patients once per cluster while resampling experimental-arm patients independently per comparison and re-computing 65th-percentile cutoffs. Combining $V$ with cluster incidence matrix $Z$ ($m = 24$ phase II clusters; $m = 18$ phase III trials), the three-level restricted maximum likelihood (REML) model[58] specifies:

$$y \sim \mathcal{N}\left(\mu\mathbf{1}, S(\sigma_c^2, \sigma_w^2)\right),$$

$$S(\sigma_c^2, \sigma_w^2) = V + \sigma_c^2 ZZ^T + \sigma_w^2 I.$$

Maximizing the REML log-likelihood over $(\log\sigma_c^2, \log\sigma_w^2)$ from five initializations yields pooled contrast $\hat{\mu} = (\mathbf{1}^T S^{-1}\mathbf{1})^{-1}\mathbf{1}^T S^{-1}y$, standard error $(\mathbf{1}^T S^{-1}\mathbf{1})^{-1/2}$, and two-sided $t(m-1)$ inference. Sensitivity analyses pair three-level REML with Bell–McCaffrey CR2 small-sample cluster-robust variance estimation and Satterthwaite degrees of freedom[59], alongside DerSimonian–Laird random-effects pooling[60] and Hartung–Knapp–Sidik–Jonkman (HKSJ) $t(K-1)$ intervals[61,62] (Supplementary Table 2B). Head-to-head estimator differences $\hat{\Delta}_{A,k} - \hat{\Delta}_{B,k}$ apply the same three-level REML and CR2 framework to the joint bootstrap covariance of paired differences.

#### 2.4 Unified two-stratum conjugate Bayesian phase III assurance (PPoS) and Maurer–Bretz graphical co-primary FWER control

Standard power calculations plug noisy early-phase effect estimates directly into confirmatory sample size formulas as if they were true parameters, overstating phase III success probabilities after small trials. Following O'Hagan, Stevens, and Campbell[63], Bayesian predictive probability of success (PPoS, or assurance) integrates frequentist confirmatory trial power over the posterior uncertainty of overall and subgroup treatment effects. Both PRIMER-IPD and PRIMER-Ref share the two-stratum Gaussian prior covariance $\Sigma_0 = \mathrm{diag}(0.15^2, 0.12^2)$ on $(\tau_{\mathrm{all}}, \beta_{\mathrm{int}})$, responder fraction $q = 0.35$, fixed-screening-budget enriched variance, and Maurer–Bretz graphical co-primary testing[64,65]. On the binary risk-difference scale ($\sigma_Y^2 = 0.22$), $\sigma_\tau = 0.15$ and $\sigma_\beta = 0.12$ specify weakly informative dispersion ($\approx \pm 29$ percentage points overall and $\approx \pm 24$ percentage points per biomarker SD). That prior scale corresponds to $4\sigma_Y^2/0.15^2 \approx 39$ pseudo-participants, allowing observed trial evidence to dominate as accrual grows.

When randomized phase II biopsies are available, adjusting for baseline prognosis sharpens posterior precision on both overall and subgroup efficacy before projecting to phase III designs. Under **PRIMER-IPD**, covariate-adjusted ordinary least squares[66,67] fits $Y_i = \alpha + \tau_{\mathrm{all}}\tilde{T}_i + \beta_{\mathrm{int}}(\tilde{T}_i S_i) + \gamma_S S_i + \gamma_W W_i + \varepsilon_i$ on centered treatment $\tilde{T}_i$, out-of-fold score $S_i$, and baseline prognosis $W_i$. Whereas the European Medicines Agency's 2022 PROCOVA qualification opinion[67] addresses historical prognostic-score adjustment for continuous endpoints, we apply linear prognostic covariate adjustment[66] directly on the risk-difference scale to obtain $(\hat{\tau}_{\mathrm{all}}, \hat{\beta}_{\mathrm{int}})^T$, sampling covariance $\hat{V}_{\mathrm{obs}}$, and residual variance $\hat{\sigma}_\varepsilon^2 \in [0.06, 0.25]$.

Posterior uncertainty over overall and continuous interaction effects then maps analytically into binary responder and non-responder strata. Under a zero-centered discovery prior, conjugate updating gives $\Sigma_{\mathrm{post}} = (\Sigma_0^{-1} + \hat{V}_{\mathrm{obs}}^{-1})^{-1}$ and $\mu_{\mathrm{post}} = \Sigma_{\mathrm{post}}\hat{V}_{\mathrm{obs}}^{-1}(\hat{\tau}_{\mathrm{all}}, \hat{\beta}_{\mathrm{int}})^T$. With standard normal density $\phi$ at $q = 0.35$, truncated-normal tail expectations are $c_+ = \phi(\Phi^{-1}(1-q))/q = 1.058$ and $c_- = \phi(\Phi^{-1}(1-q))/(1-q) = 0.570$. Linear projection $M = \begin{pmatrix} 1 & 0 \\ 1 & c_+ \end{pmatrix}$ maps the posterior to $(\tau_{\mathrm{all}}, \tau_+)^T \sim \mathcal{N}(\mu_2, \Sigma_2)$ with $\mu_2 = M\mu_{\mathrm{post}}$, $\Sigma_2 = M\Sigma_{\mathrm{post}}M^T$, and $\mu_- = (1, -c_-)\mu_{\mathrm{post}}$.

Comparing biomarker enrichment fairly against all-comer and co-primary designs requires holding patient screening effort fixed, because enrolling only the top $35\%$ reduces randomized sample size to $qN_{\mathrm{screen}}$. For a phase III trial screening $N_{\mathrm{screen}}$ candidates, all-comer sampling variance is $s_{\mathrm{all}}^2 = 4\hat{\sigma}_{\varepsilon}^2/N_{\mathrm{screen}}$ and fixed-screening-budget enriched variance is $s_+^2 = 4\hat{\sigma}_{\varepsilon}^2/(qN_{\mathrm{screen}})$. Writing $V_{\mathrm{samp}} = \begin{pmatrix} s_{\mathrm{all}}^2 & s_{\mathrm{all}}^2 \\ s_{\mathrm{all}}^2 & s_+^2 \end{pmatrix}$ and $D = \mathrm{diag}(s_{\mathrm{all}}, s_+)$, marginalizing over $(\tau_{\mathrm{all}}, \tau_+)$ yields joint predictive test statistics $Z = (Z_{\mathrm{all}}, Z_+)^T \sim \mathcal{N}(\mu_Z, \Sigma_Z)$ with $\mu_Z = D^{-1}\mu_2$ and $\Sigma_Z = D^{-1}(\Sigma_2 + V_{\mathrm{samp}})D^{-1}$. All-comer assurance, enriched assurance, and Maurer–Bretz graphical co-primary assurance ($\alpha_{\mathrm{all}} = 0.020$, $\alpha_+ = 0.005$ with bidirectional $\alpha$-recycling to $0.025$, controlling one-sided FWER $\leq 2.5\%$) follow in closed form:

$$\mathrm{PPoS}_{\mathrm{All}}(N_{\mathrm{screen}}) = \Phi\left(\frac{\mu_{Z,1} - \Phi^{-1}(0.975)}{\sqrt{\Sigma_{Z,11}}}\right),$$

$$\mathrm{PPoS}_{\mathrm{Enr}}(qN_{\mathrm{screen}}) = \Phi\left(\frac{\mu_{Z,2} - \Phi^{-1}(0.975)}{\sqrt{\Sigma_{Z,22}}}\right),$$

$$\mathrm{PPoS}_{\mathrm{CoPrimary}}(N_{\mathrm{screen}}) = 1 - \Phi_2((\Phi^{-1}(0.980), \Phi^{-1}(0.995));\ \mu_Z, \Sigma_Z).$$

For unprofiled ClinicalTrials.gov phase III protocols lacking trial biopsies, **PRIMER-Ref** combines pre-phase III clinical evidence with reference tissue responder prevalence and comparator overlap on the same conjugate scale. Prompt C2 extracts pre-phase III responder effect $d_{\mathrm{int}}$, supporting sample size $n_{\mathrm{P2}}$, endpoint concordance $\kappa_{\mathrm{ep}}$, comparator hurdle $\rho_{\mathrm{soc}}$, and time-to-event indicator $I_{\mathrm{tte}}$, while the reference sandbox locks $q_{\mathrm{eff}}(X_{\mathrm{ref}})$ and $\rho_{\mathrm{ctrl}}(X_{\mathrm{ref}})$ (Supplementary Note 1.1). Confirmatory precision is evaluated at the ICH E9 benchmark ($\sigma_Y^2 = 0.22$, $d_{\mathrm{MCID}} = 0.25$, $N_{\mathrm{des}} = 672.5$, critical threshold $\tau_{\mathrm{crit}} = \Phi^{-1}(0.975)\sqrt{4\sigma_Y^2/N_{\mathrm{des}}}$). Projection $M_{\mathrm{prior}} = \begin{pmatrix} 1 & c_+ \\ 1 & -c_- \end{pmatrix}$ yields stratum prior covariance $\Sigma_{0,\mathrm{str}} = M_{\mathrm{prior}}\Sigma_0 M_{\mathrm{prior}}^T$ centered at PRIMER-Ref's $50.0\%$ all-comer equipoise prior $\mu_0 = (2\tau_{\mathrm{crit}}, 0)^T$. With translated clinical effect $d_{\mathrm{clin}} = \kappa_{\mathrm{ep}} d_{\mathrm{int}}$, the stratum observation vector $\hat{\tau}_{\mathrm{obs}}$ and diagonal observation covariance $V_{\mathrm{obs}} = \mathrm{diag}(v_{\mathrm{obs},+}, v_{\mathrm{obs},-})$ are:

$$\hat{\tau}_{\mathrm{obs},+} = \sigma_Y d_{\mathrm{clin}},$$

$$\hat{\tau}_{\mathrm{obs},-} = -\sigma_Y \max(0, \rho_{\mathrm{soc}} - d_{\mathrm{clin}})(1 + \rho_{\mathrm{ctrl}}),$$

$$v_{\mathrm{obs},+} = (1 + I_{\mathrm{tte}})\frac{4\sigma_Y^2}{q_{\mathrm{eff}} n_{\mathrm{P2}}} + (1 - \kappa_{\mathrm{ep}}^2)\Sigma_{0,\mathrm{str},11},$$

$$v_{\mathrm{obs},-} = (1 + I_{\mathrm{tte}})\frac{4\sigma_Y^2}{(1 - q_{\mathrm{eff}}) n_{\mathrm{P2}}} + (1 - \kappa_{\mathrm{ep}}^2)\Sigma_{0,\mathrm{str},22}.$$

Conjugate updating gives $\Sigma_{\mathrm{str}} = (\Sigma_{0,\mathrm{str}}^{-1} + V_{\mathrm{obs}}^{-1})^{-1}$ and $\mu_{\mathrm{str}} = \Sigma_{\mathrm{str}}(\Sigma_{0,\mathrm{str}}^{-1}\mu_0 + V_{\mathrm{obs}}^{-1}\hat{\tau}_{\mathrm{obs}})$, which project to $(\tau_{\mathrm{all}}, \tau_+)^T$ via $L = \begin{pmatrix} q_{\mathrm{eff}} & 1 - q_{\mathrm{eff}} \\ 1 & 0 \end{pmatrix}$ and enter the assurance equations above at $N_{\mathrm{screen}} = N_{\mathrm{des}}$. Sweeping $N_{\mathrm{des}}$ across $[300, 850]$ left post-cutoff discrimination virtually unchanged (AUPRC = 0.923 to 0.928; AUROC = 0.813 to 0.821).

Decision boundaries match the clinical evidence and regulatory posture at each transition. With randomized phase II IPD under $\mu_0 = (0, 0)^T$, candidates stop below the null-calibrated futility gate ($\gamma_{\mathrm{go}} = 23.6\%$ reference gate at $20.0\%$ null advancement), select biomarker enrichment when $\mathrm{PPoS}_{\mathrm{Enr}} > \mathrm{PPoS}_{\mathrm{CoPrimary}}$ with $\mu_+ > \mu_-$, and select graphical co-primary testing otherwise. Without trial IPD, PRIMER-Ref adopts a $50.0\%$ Bayesian equipoise prior for therapies already advancing in pivotal phase III, consistent with US Food and Drug Administration (FDA) Enrichment Guidance[68] on retaining biomarker-negative patients when lack of benefit is uncertain and pre-specifying co-primary alpha allocation. PRIMER-Ref therefore recommends graphical co-primary testing when $\mathrm{PPoS}_{\mathrm{All}} \geq 50.0\%$, recommends biomarker enrichment when $\mathrm{PPoS}_{\mathrm{All}} < 50.0\%$ and $\mathrm{PPoS}_{\mathrm{Enr}} \geq 50.0\%$, and flags futility risk when both fall below $50.0\%$.

### Supplementary Note 3: Extended confirmatory survival analyses, operational audits, routing sensitivity, and cross-family LLM replication

#### 3.1 Confirmatory phase III Cox survival interactions and frozen cross-trial transfers (Supplementary Tables 1C and 1D)

Reference-locked pathway priors separated active-comparator dilution from broadly active and survival-null regimens across six large confirmatory phase III time-to-event trials ($N \geq 250$, $\geq 100$ events), satisfying Grambsch–Therneau Schoenfeld proportional hazards checks[69] throughout (Supplementary Table 1C). In first-line renal cell carcinoma (JAVELIN Renal 101[28], $N = 726$, $358$ events), sunitinib controls angiogenesis-driven tumors in unselected patients (all-comer progression-free survival [PFS] hazard ratio [HR] = 0.65). There, PRIMER-Ref isolated a pronounced PFS advantage for avelumab plus axitinib in biomarker-positive patients (HR = 0.50, $P = 1.6 \times 10^{-4}$) versus minimal separation in biomarker-negative patients (HR = 0.79; interaction $P = 0.0318$). Conversely, when control therapy did not saturate the target pathway, survival gains spanned both strata in CheckMate 025 nivolumab[29] (overall survival [OS] HR = 0.64 versus 0.69, interaction $P = 0.79$) and ICON7 ovarian cancer bevacizumab[35] (PFS HR = 0.73 versus 0.70, interaction $P = 0.88$). Across all three survival-null trials, PRIMER-Ref avoided false subgroup splits across MATADOR breast cancer[31] ($P = 0.81$), GOYA lymphoma[39] ($P = 0.80$), and AVAglio glioblastoma[36] ($P = 0.73$; full stratum HRs and 95% CIs in Supplementary Table 1C).

Freezing models on phase II data without accessing phase III outcomes confirmed external generalization across drug classes and profiling platforms (Supplementary Table 1D). Locked on phase II IMmotion150 atezolizumab monotherapy[14] ($N = 163$; $19{,}843$ shared transcripts), PRIMER-IPD stratified phase III JAVELIN Renal 101[28] objective response (contrast +17.6%, $P = 0.023$) and primary PFS (HR = 0.46 versus 0.83, interaction $P = 0.0051$). Both PRIMER-Ref (PFS interaction $P = 0.0318$) and combination-locked PRIMER-IPD (response interaction $P = 0.0162$) transferred similarly, whereas the phase II-trained orthogonalized R-learner attenuated on response (+7.3%) and PFS (HR = 0.58 versus 0.71, interaction $P = 0.27$). Transferring across platforms from I-SPY 2 microarrays[8] ($N = 250$) to BrighTNess RNA-seq[32] ($N = 360$; $17{,}286$ shared transcripts) yielded responder contrasts of +18.6% for PRIMER-Ref and +12.7% for PRIMER-IPD versus +10.5% for the phase II-trained R-learner. All models remained appropriately null on the BrighTNess veliparib add-on control and the GLARIUS[18] to AVAglio[36] glioblastoma transfer (Supplementary Table 1D).

#### 3.2 Multi-LLM replication, hyperparameter and sample size sweeps, and operational clinical audits (Supplementary Tables 2 to 5)

Dependence-aware meta-analyses and cross-model replications confirmed that responder discovery reflected shared biological structure rather than a single LLM or independence assumption (Supplementary Tables 2A and 2B). In three-level shared-control REML pooling across all 38 phase II comparisons ($m = 24$ clusters), PRIMER-IPD outperformed the orthogonalized R-learner by +9.58% (two-sided $t(23)$ $P = 0.0440$). Zero-IPD PRIMER-Ref likewise exceeded the R-learner in phase II (+7.83%, $P = 0.1167$) and across the 21 active confirmatory phase III comparisons (+5.51%, $P = 0.1282$; CR2 and HKSJ intervals in Supplementary Table 2B). Across six LLMs from Anthropic, Google, and OpenAI (training knowledge cutoffs on or before June 2026), pooled phase II contrasts spanned +6.8% to +12.6% for PRIMER-Ref and +8.0% to +16.0% for PRIMER-IPD. An independently paraphrased protocol prompt (Template B) yielded +16.1% ($P = 6.7 \times 10^{-5}$; Supplementary Table 2A).

Sensitivity and scaling analyses established broad stability across shrinkage weights and prevalence thresholds while delineating small-sample clinical limits (Supplementary Tables 3 and 4). Pooled PRIMER-IPD contrasts formed a flat plateau across $n_0 \in [150, 500]$ (+13.0% to +14.6%; Supplementary Table 3A), and both PRIMER workflows outperformed single target expression and the R-learner across positivity cutoffs $q \in [0.20, 0.60]$ (Supplementary Table 3C). In controlled subsampling across the 8 phase II cohorts with $N \geq 235$ on fixed validation sets (Supplementary Table 3B), PRIMER-IPD rose smoothly from +16.5% at $n = 50$ to +20.2% at $n = 200$ versus +9.6% to +13.4% for the R-learner. Unsubsampled stratification across small ($N < 75$, 20 comparisons where only 3/20 showed significant overall activity), medium ($75 \leq N < 200$, 9 comparisons), and large ($N \geq 200$, 9 comparisons) studies documented the expected boundary of small, largely inactive phase II cohorts (Supplementary Table 4).

Operational clinical audits ruled out patient-record memorization and confirmed compatibility with real-time sequential trial enrollment (Supplementary Table 5). Across 600 probes of 100 open-access NCBI GEO participant profiles spanning all six LLMs (Supplementary Table 5A), GSM accession recall was 0/600, and five-gene outcome accuracy with real accessions matched anonymized IDs (63.0% versus 61.0%, McNemar $P = 0.75$ for Claude Fable 5.2). Across all 28 phase II comparisons with $N \geq 55$ (Supplementary Table 5B), locking gene moments and $\tau_{\mathrm{CDx}}$ on an initial unlabelled run-in ($n_{\mathrm{ref}} \leq 40$) preserved patient-level scores (mean $r = 0.9872$) and post-run-in responder contrasts (+15.17% sequential versus +12.53% full-cohort).

##### 3.3 Exploratory phase III routing breakdown, historical confirmatory case series, cohort-size threshold sweeps, discordant-prior protection, and 10,000-null FWER control (Supplementary Table 6)

End-of-phase II Bayesian assurance routing across all 38 unsplit phase II comparisons ($N_{\mathrm{screen}} = 300$, $\gamma_{\mathrm{go}} = 23.6\%$) aligned closely with published outcomes of subsequent confirmatory programs (Supplementary Table 6A). PRIMER-IPD recommended 6 futility stops, 9 biomarker-enriched designs, and 23 graphical co-primary designs, agreeing with PRIMER-Ref on 37/38 comparisons versus 28/38 for R-learner routing. All 6 PRIMER futility stops failed subsequent confirmatory trials or halted without approval: ixabepilone in TITAN[70], bevacizumab in AVAglio[36] and EORTC 26101[71], abatacept prevention in TrialNet TN-18[72], lactoferrin after PREVAIL[27], and lapatinib monotherapy in GeparQuinto[73] and ALTTO[74]. By contrast, R-learner routing advanced survival-null ARTE bevacizumab[17] and discontinued I-SPY 2 trebananib[8] while stopping active TRIO-US B07 dual HER2 blockade[4].

Published confirmatory readouts across PRIMER-IPD's 9 biomarker-enriched recommendations likewise distinguished unscreened dilution from targeted patient selection (Supplementary Table

6A). None of the enrichment-selected regimens succeeded as unscreened therapy over active control across AVAglio[36], ALTTO[74], or KRISTINE[75]. Conversely, all 4 regimens evaluated in biomarker-defined or clinically enriched phase III populations met a primary endpoint in that population, including IMmotion151[76] (programmed death-ligand 1 [PD-L1]-positive PFS co-primary met; intention-to-treat OS missed) and eosinophilic asthma MENSA[77]. The other 2 enriched regimens were triple-negative BrighTNess[32] (pathologic complete response elevated over paclitaxel alone; veliparib add-on null) and residual HER2-positive KATHERINE[78].

Confirmatory outcomes across PRIMER-IPD's 23 graphical co-primary recommendations stratified cleanly by predicted assurance (Supplementary Table 6A). Ten phase II regimens were not advanced to same-regimen phase III trials (including I-SPY 2 durvalumab plus olaparib[9]). Among the 6 launched programs with co-primary PPoS $\geq 70.0\%$, all 6 met primary endpoints and achieved FDA approval: siltuximab (MCD2001[6]), pembrolizumab (KEYNOTE-522[79]), teplizumab (TrialNet TN-10[80] and PROTECT[81]), fulvestrant (CONFIRM[82]), pertuzumab (APHINITY[83]), and dupilumab (SOLO 1 and 2[84]). The remaining 7 intermediate-assurance launches reflected mixed confirmatory readouts across 1 adjuvant win (ExteNET[85]), 4 neoadjuvant-to-adjuvant endpoint splits (NSABP B-27[86], NeoALTTO[87] and ALTTO[74], and GeparQuinto[88] and BEATRICE[89]), and 2 glioblastoma survival misses (EORTC 26101[71] and GBM AGILE[90]).

Controlled resampling benchmarks confirmed higher confirmatory launch precision and robustness across cohort size cutoffs (Supplementary Tables 6B and 6C). In the 13-program resampling benchmark (25 replications; Supplementary Table 6B), launched success across the 10 disjoint phase II splits reached 34.3% for PRIMER-Ref and 33.7% for PRIMER-IPD versus 17.8% for conventional gating and 20.0% for R-learner routing. Across the 3 external phase II to phase III pairs, launched wins reached 25/35 for PRIMER-Ref and 25/36 for PRIMER-IPD versus 21/26 for R-learner routing. Because unsplit cohort sizes exhibit a natural gap between $N = 100$ and $N = 163$, every cutoff from $N \geq 101$ to $N \geq 160$ selects the identical 13 programs. Sweeping the threshold from $N \geq 100$ (14 programs) to $N \geq 240$ (9 programs) preserved PRIMER's gain throughout (35.9% to 45.5% PRIMER-IPD versus 26.8% to 37.5% R-learner; Supplementary Table 6C).

Discordant-prior and global-null simulations verified protection against erroneous subgroup restriction alongside strict regulatory error control (Supplementary Tables 6B and 6D). Across all 8 phase II cohorts with $\mathrm{ATE}_{\mathrm{all}} \geq +10\%$ where PRIMER-Ref initially pointed in the wrong subgroup direction, empirical calibration in PRIMER-IPD prevented erroneous subgroup restriction in 99% to 100% of 100 discovery splits (Supplementary Table 6D). Across $10{,}000$ simulated global null phase III trials ($n = 300$, $Y \perp T$), Maurer–Bretz graphical co-primary testing controlled one-sided FWER at 2.39% within the $2.50\%$ regulatory bound (versus 4.71% for unadjusted dual testing).

##### 3.4 Post-cutoff 2026 phase III validation and independent Google Gemini 4 Carbon replication (Supplementary Table 7)

Evaluating blinded PRIMER-Ref across all 108 phase III superiority readouts reported after the June 2026 training knowledge cutoff (79,693 participants, July 1 to November 21, 2026; outcome recall 0/108) confirmed prospective discrimination and calibration (Supplementary Tables 7A and 7B). Continuous all-comer PPoS achieved AUPRC[91] of 0.924 and AUROC of 0.817 (Mann–Whitney $P = 6.8 \times 10^{-7}$, Brier score 0.158; bootstrap 95% CIs in Supplementary Table 7A). Reference tissue responder prevalence $q_{\text{eff}}(X_{\text{ref}})$ alone separated trials meeting versus missing primary endpoints (57.5% versus 49.8%, $P = 0.0028$).

Pre-readout design routes stratified observed primary endpoint success across graphical co-primary (71/82, 86.6%), biomarker-enriched (7/15, 46.7%), and futility-risk (2/11, 18.2%; Pearson $\chi^2$ $P = 2.4 \times 10^{-7}$) recommendations. Representative examples included co-primary FUSION (NCT04768972, $\text{PPoS}_{\text{All}} = 55.2\%$, met primary) and dilution-flagged EASi-KIDNEY (NCT06531824, $\text{PPoS}_{\text{All}} = 33.9\%$ versus $\text{PPoS}_{\text{Enr}} = 53.0\%$, missed unstratified primary). Because PRIMER-Ref evaluates each phase III protocol as registered, protocols whose eligibility already selected the target pathway were credited up front into the co-primary tier (48/54, 88.9% primary endpoint success) rather than recommended for further enrichment. Conversely, all 15 enrichment-recommended protocols conducted primary phase III testing in unscreened (13/15) or broadly receptor-gated (2/15) populations without pathway-specific selection, and their observed 46.7% (7/15) success closely matched PRIMER-Ref's 45.3% mean predicted unenriched $\text{PPoS}_{\text{All}}$ (versus 57.2% mean predicted $\text{PPoS}_{\text{Enr}}$ had they enriched).

Independent cross-family replication confirmed that post-cutoff prospective accuracy did not depend on a single model provider (Supplementary Table 7A). Re-executing the full blinded PRIMER-Ref pipeline across all 108 post-cutoff 2026 protocols with Google Gemini 4 Carbon (June 2026 training knowledge cutoff) yielded AUPRC = 0.918 and AUROC = 0.789 (two-sided Mann–Whitney $P = 5.6 \times 10^{-6}$). Across its 105 zero-recall readouts, Gemini 4 Carbon likewise reached AUROC = 0.791 ($P = 7.1 \times 10^{-6}$). Continuous $\text{PPoS}_{\text{All}}$ predictions correlated closely between Anthropic Claude Fable 5.2 and Google Gemini 4 Carbon (Pearson $r = 0.895$), with 98.1% exact primary target concordance and 82.4% exact three-route design agreement.

#### Supplementary Note 4: Cryptographic SHA-256 pre-registration and prospective subgroup verification protocol (207 ongoing phase III trials)

Cryptographic pre-registration provides a tamper-evident prospective test of PRIMER-Ref as ongoing pivotal trials report primary readouts between late 2026 and 2028. Prior to clinical unblinding, we locked PRIMER-Ref gene modules, CDx cutoffs, and design recommendations across all 207 ongoing, blinded phase III superiority trials (225,329 planned participants; Supplementary Table 8):

- **Cryptographic seal timestamp:** November 25, 2026 (2026-11-25T05:54:51Z UTC).
- **Tabular census SHA-256 digest (`PROSPECTIVE_2027_PHASE3_CENSUS_PRIMER_V22.csv`):** `2d8932b447af62a7f60b12b546feae9bc82b02b61b0035f4d757b1075a69563f`.
- **Structured registry SHA-256 digest (`PROSPECTIVE_2027_PHASE3_CENSUS_PRIMER_V22.json`):** `3c1b76905c547ee9b2bcbe7ddbbc99f549b95b4118db7bdfd5e614562b34f1a7`.
- **Preregistered routing distribution:** PRIMER-Ref assigned 140 trials to graphical co-primary testing, including *ERBB2*-mutant lung cancer Beamion LUNG-2 (NCT06151574, all-comer PPoS = 79.7%). It routed 22 trials to biomarker enrichment (19 enrolling 10,394 unscreened participants, including PACIFIC-4 [NCT03833154] and TOPAZ-2 [NCT04961567]) and 45 trials (117,190 participants, including BalanceD-HF [NCT06307652]) to futility risk.
- **Prospective subgroup verification protocol:** Each sealed record archives variance-verified positive target genes $\tilde{G}_+$, negative resistance genes $\tilde{G}_-$ (locked in 206 of 207 protocols), and comparator genes $G_{\text{ctrl}}$. Records also lock the matched reference tissue accession, 65th-percentile cutoff $\tau_{\text{CDx}}$, $(q_{\text{eff}}, \rho_{\text{ctrl}})$, all-comer, co-primary, and enriched PPoS, and a falsifiable responder subgroup hypothesis. As trials unblind, independent investigators can verify file integrity against the SHA-256 digests above and adjudicate registered primary endpoints under the pre-specified rules in Supplementary Note 1.2. Where baseline trial biospecimens enter public repositories, the frozen module weights and $\tau_{\text{CDx}}$ can be evaluated directly on patient-level subgroup outcomes without refitting.

#### Guide to Supplementary Tables 1 to 8

All tabular datasets for Supplementary Tables 1 to 8 reside in the companion Excel workbook *PRIMER_Nature_Medicine_Supplementary_Tables.xlsx*. An opening Contents worksheet indexes 19 landscape data tabs (Table S1A through Table S8) with frozen headers, explicit clinical units, and unabbreviated gene-weight dictionaries:

- **Supplementary Table 1 (Table S1A to Table S1D):** Evaluates patient-level responder discovery, confirmatory phase III survival stratification, and external cross-trial generalization across all 60 randomized molecular comparisons. Table S1A covers the 38 phase II discovery comparisons, Table S1B covers the 22 confirmatory phase III comparisons, Table S1C summarizes Cox survival interactions across six large time-to-event trials, and Table S1D details five frozen phase II to phase III transfers.

- **Supplementary Table 2 (Table S2A and Table S2B):** Benchmarks PRIMER-IPD and PRIMER-Ref against cross-fitted causal machine learning and non-causal clinical baselines under shared-control cluster dependence. Table S2A presents the 23-method phase II leaderboard across six LLMs and eight comparators, while Table S2B compares DerSimonian–Laird, three-level shared-control REML, CR2 cluster-robust, and Agresti–Caffo HKSJ meta-analyses across phase II and phase III benchmarks.

- **Supplementary Table 3 (Table S3A to Table S3C):** Characterizes robustness to prior shrinkage strength, discovery sample size, and biomarker positivity thresholds. Table S3A sweeps the empirical Bayes constant $n_0 \in [0, \infty]$, Table S3B traces controlled sample size scaling ($n = 50$ to $200$) on fixed held-out cohorts ($N \geq 235$), and Table S3C varies responder prevalence cutoffs across $q \in [0.20, 0.60]$.

- **Supplementary Table 4 (Table S4):** Delineates empirical operating boundaries across unsubsampled trial sizes by stratifying all 38 phase II comparisons into small ($N < 75$), medium ($75 \leq N < 200$), and large ($N \geq 200$) cohorts across PRIMER-IPD, PRIMER-Ref, the orthogonalized R-learner, and single target expression.

- **Supplementary Table 5 (Table S5A and Table S5B):** Audits foundation model patient-record de-memorization and prospective real-time clinical accrual. Table S5A evaluates sample-identifier recall and paired real-accession versus anonymized-identifier accuracy across 600 open-access NCBI GEO probes and six LLMs, while Table S5B compares one-by-one sequential normalization ($n_{\text{ref}} \leq 40$ run-in) against full-cohort scoring across 28 phase II comparisons.

- **Supplementary Table 6 (Table S6A to Table S6D):** Assesses end-of-phase II Bayesian assurance routing and protection against discordant biological priors. Table S6A pairs all 38 phase II routing calls with published confirmatory trial outcomes, while Table S6B summarizes the 13-program resampling benchmark and 10,000-null FWER check. Table S6C sweeps cohort size eligibility thresholds from $N \geq 100$ to $N \geq 240$, and Table S6D quantifies safeguard rates against erroneous subgroup restriction across 8 discordant-prior comparisons.

- **Supplementary Table 7 (Table S7A and Table S7B):** Validates blinded PRIMER-Ref predictions across all 108 post-cutoff phase III superiority readouts reported between July 1 and November 21, 2026. Table S7A summarizes precision-recall and ROC discrimination, Brier calibration, reference tissue dilution contributions, three-route outcome stratification, and Google Gemini 4 Carbon replication, while Table S7B provides the complete trial-by-trial protocol, module, and primary-outcome ledger.
- **Supplementary Table 8 (Table S8):** Archives the cryptographically sealed prospective census across all 207 ongoing blinded phase III superiority trials with primary readouts expected through 2028. Each record locks variance-verified gene weights, the matched reference atlas and 65th-percentile CDx cutoff, all-comer, co-primary, and enriched PPoS predictions, and a falsifiable responder hypothesis.

#### Supplementary References


1. Seal, R. L. et al. Genenames.org: the HGNC resources in 2023. *Nucleic Acids Res.* **51**, D1003–D1009 (2023).
2. Sweeney, L. $k$-anonymity: a model for protecting privacy. *Int. J. Uncertain. Fuzziness Knowl.-Based Syst.* **10**, 557–570 (2002).
3. Barrett, T. et al. NCBI GEO: archive for functional genomics data sets – update. *Nucleic Acids Res.* **41**, D991–D995 (2013).
4. Hurvitz, S. A. et al. Pathologic and molecular responses to neoadjuvant trastuzumab and/or lapatinib from a phase II randomized trial in HER2-positive breast cancer (TRIO-US B07). *Nat. Commun.* **11**, 5824 (2020).
5. Horak, C. E. et al. Biomarker analysis of neoadjuvant doxorubicin/cyclophosphamide followed by ixabepilone or paclitaxel in early-stage breast cancer. *Clin. Cancer Res.* **19**, 1587–1595 (2013).
6. van Rhee, F. et al. Siltuximab for multicentric Castleman's disease: a randomised, double-blind, placebo-controlled trial. *Lancet Oncol.* **15**, 966–974 (2014).
7. Pierson, S. K. et al. CXCL13 is a predictive biomarker in idiopathic multicentric Castleman disease. *Nat. Commun.* **13**, 7236 (2022).
8. Wolf, D. M. et al. Redefining breast cancer subtypes to guide treatment prioritization and maximize response: predictive biomarkers across 10 cancer therapies. *Cancer Cell* **40**, 609–623 (2022).
9. Pusztai, L. et al. Durvalumab with olaparib and paclitaxel for high-risk HER2-negative stage II/III breast cancer: results from the adaptively randomized I-SPY2 trial. *Cancer Cell* **39**, 989–998 (2021).
10. Guarneri, V. et al. Preoperative chemotherapy plus trastuzumab, lapatinib, or both in human epidermal growth factor receptor 2-positive operable breast cancer: results of the randomized phase II CHER-LOB study. *J. Clin. Oncol.* **30**, 1989–1995 (2012).
11. Nahleh, Z. A. et al. SWOG S0800 (NCI CDR0000636131): addition of bevacizumab to neoadjuvant nab-paclitaxel with dose-dense doxorubicin and cyclophosphamide improves

pathologic complete response (pCR) rates in inflammatory or locally advanced breast cancer. *Breast Cancer Res. Treat.* **158**, 485–495 (2016).

12. Martin, M. et al. Genomic predictors of response to doxorubicin versus docetaxel in primary breast cancer. *Breast Cancer Res. Treat.* **128**, 127–136 (2011).

13. Kuter, I. et al. Dose-dependent change in biomarkers during neoadjuvant endocrine therapy with fulvestrant: results from NEWEST, a randomized phase II study. *Breast Cancer Res. Treat.* **133**, 237–246 (2012).

14. McDermott, D. F. et al. Clinical activity and molecular correlates of response to atezolizumab alone or in combination with bevacizumab versus sunitinib in renal cell carcinoma. *Nat. Med.* **24**, 749–757 (2018).

15. Ree, A. H. et al. First-line oxaliplatin-based chemotherapy and nivolumab for metastatic microsatellite-stable colorectal cancer – the randomised METIMMOX trial. *Br. J. Cancer* **130**, 1921–1928 (2024).

16. Taal, W. et al. Single-agent bevacizumab or lomustine versus a combination of bevacizumab plus lomustine in patients with recurrent glioblastoma (BELOB trial): a randomised controlled phase 2 trial. *Lancet Oncol.* **15**, 943–953 (2014).

17. Wirsching, H.-G. et al. Bevacizumab plus hypofractionated radiotherapy versus radiotherapy alone in elderly patients with glioblastoma: the randomized, open-label, phase II ARTE trial. *Ann. Oncol.* **29**, 1423–1430 (2018).

18. Herrlinger, U. et al. Bevacizumab plus irinotecan versus temozolomide in newly diagnosed $O^6$-methylguanine-DNA methyltransferase nonmethylated glioblastoma: the randomized GLARIUS trial. *J. Clin. Oncol.* **34**, 1611–1619 (2016).

19. Lombardi, G. et al. Regorafenib compared with lomustine in patients with relapsed glioblastoma (REGOMA): a multicentre, open-label, randomised, controlled, phase 2 trial. *Lancet Oncol.* **20**, 110–119 (2019).

20. Jackson, D. J. et al. Mepolizumab for urban children with exacerbation-prone eosinophilic asthma in the USA (MUPPITS-2): a randomised, double-blind, placebo-controlled, parallel-group trial. *Lancet* **400**, 502–511 (2022).

21. Guttman-Yassky, E. et al. Dupilumab progressively improves systemic and cutaneous abnormalities in patients with atopic dermatitis. *J. Allergy Clin. Immunol.* **143**, 155–172 (2019).

22. Pescovitz, M. D. et al. Rituximab, B-lymphocyte depletion, and preservation of beta-cell function. *N. Engl. J. Med.* **361**, 2143–2152 (2009).

23. Orban, T. et al. Co-stimulation modulation with abatacept in patients with recent-onset type 1 diabetes: a randomised, double-blind, placebo-controlled trial. *Lancet* **378**, 412–419 (2011).

24. Herold, K. C. et al. Teplizumab (anti-CD3 mAb) treatment preserves C-peptide responses in patients with new-onset type 1 diabetes in a randomized controlled trial: metabolic and immunologic features at baseline identify a subgroup of responders. *Diabetes* **62**, 3766–3774 (2013).

25. St. Clair, E. W. et al. Clinical efficacy and safety of baminercept, a lymphotoxin β receptor fusion protein, in primary Sjögren's syndrome: results from a phase II randomized, double-blind, placebo-controlled trial. *Arthritis Rheumatol.* **70**, 1470–1480 (2018).

26. Khoury, S. J. et al. ACCLAIM: a randomized trial of abatacept (CTLA4-Ig) for relapsing-remitting multiple sclerosis. *Mult. Scler.* **23**, 686–695 (2017).

27. Muscedere, J. et al. Prevention of nosocomial infections in critically ill patients with lactoferrin: a randomized, double-blind, placebo-controlled study. *Crit. Care Med.* **46**, 1450–1456 (2018).

28. Motzer, R. J. et al. Avelumab plus axitinib versus sunitinib in advanced renal cell carcinoma: biomarker analysis of the phase 3 JAVELIN Renal 101 trial. *Nat. Med.* **26**, 1733–1741 (2020).

29. Braun, D. A. et al. Interplay of somatic alterations and immune infiltration modulates response to PD-1 blockade in advanced clear cell renal cell carcinoma. *Nat. Med.* **26**, 909–918 (2020).

30. Petrylak, D. P. et al. Ramucirumab plus docetaxel versus placebo plus docetaxel in patients with locally advanced or metastatic urothelial carcinoma after platinum-based therapy (RANGE): a randomised, double-blind, phase 3 trial. *Lancet* **390**, 2266–2277 (2017).

31. van Rossum, A. G. J. et al. Adjuvant dose-dense doxorubicin-cyclophosphamide versus docetaxel-doxorubicin-cyclophosphamide for high-risk breast cancer: first results of the randomised MATADOR trial (BOOG 2004-04). *Eur. J. Cancer* **102**, 40–48 (2018).

32. Loibl, S. et al. Addition of the PARP inhibitor veliparib plus carboplatin or carboplatin alone to standard neoadjuvant chemotherapy in triple-negative breast cancer (BrighTNess): a randomised, phase 3 trial. *Lancet Oncol.* **19**, 497–509 (2018).

33. Bonnefoi, H. et al. TP53 status for prediction of sensitivity to taxane versus non-taxane neoadjuvant chemotherapy in breast cancer (EORTC 10994/BIG 1-00): a randomised phase 3 trial. *Lancet Oncol.* **12**, 527–539 (2011).

34. Gianni, L. et al. Neoadjuvant chemotherapy with trastuzumab followed by adjuvant trastuzumab versus neoadjuvant chemotherapy alone, in patients with HER2-positive locally advanced breast cancer (the NOAH trial): a randomised controlled superiority trial with a parallel HER2-negative cohort. *Lancet* **375**, 377–384 (2010).

35. Perren, T. J. et al. A phase 3 trial of bevacizumab in ovarian cancer. *N. Engl. J. Med.* **365**, 2484–2496 (2011).

36. Chinot, O. L. et al. Bevacizumab plus radiotherapy–temozolomide for newly diagnosed glioblastoma. *N. Engl. J. Med.* **370**, 709–722 (2014).

37. Baumert, B. G. et al. Temozolomide chemotherapy versus radiotherapy in high-risk low-grade glioma (EORTC 22033-26033): a randomised, open-label, phase 3 intergroup study. *Lancet Oncol.* **17**, 1521–1532 (2016).

38. Bruix, J. et al. Regorafenib for patients with hepatocellular carcinoma who progressed on sorafenib treatment (RESORCE): a randomised, double-blind, placebo-controlled, phase 3 trial. *Lancet* **389**, 56–66 (2017).

39. Vitolo, U. et al. Obinutuzumab or rituximab plus cyclophosphamide, doxorubicin, vincristine, and prednisone in previously untreated diffuse large B-cell lymphoma. *J. Clin. Oncol.* **35**, 3529–3537 (2017).

40. Sonneveld, P. et al. Bortezomib induction and maintenance treatment in patients with newly diagnosed multiple myeloma: results of the randomized phase III HOVON-65/GMMG-HD4 trial. *J. Clin. Oncol.* **30**, 2946–2955 (2012).

41. Richardson, P. G. et al. Bortezomib or high-dose dexamethasone for relapsed multiple myeloma. *N. Engl. J. Med.* **352**, 2487–2498 (2005).

42. Mulligan, G. et al. Gene expression profiling and correlation with outcome in clinical trials of the proteasome inhibitor bortezomib. *Blood* **109**, 3177–3188 (2007).

43. Sands, B. E. et al. Ustekinumab as induction and maintenance therapy for ulcerative colitis. *N. Engl. J. Med.* **381**, 1201–1214 (2019).

44. Lebwohl, M. et al. Phase 3 studies comparing brodalumab with ustekinumab in psoriasis. *N. Engl. J. Med.* **373**, 1318–1328 (2015).

45. Griffiths, C. E. M. et al. Comparison of ustekinumab and etanercept for moderate-to-severe psoriasis. *N. Engl. J. Med.* **362**, 118–128 (2010).

46. Sprung, C. L. et al. Hydrocortisone therapy for patients with septic shock. *N. Engl. J. Med.* **358**, 111–124 (2008).

47. Boutron, I., Dutton, S., Ravaud, P. & Altman, D. G. Reporting and interpretation of randomized controlled trials with statistically nonsignificant results for primary outcomes. *JAMA* **303**, 2058–2064 (2010).

48. International Council for Harmonisation. *ICH Harmonised Tripartite Guideline: Statistical Principles for Clinical Trials E9* (ICH, 1998).

49. Nie, X. & Wager, S. Quasi-oracle estimation of heterogeneous treatment effects. *Biometrika* **108**, 299–319 (2021).

50. Chernozhukov, V. et al. Double/debiased machine learning for treatment and structural parameters. *Econom. J.* **21**, C1–C68 (2018).

51. Hoerl, A. E. & Kennard, R. W. Ridge regression: biased estimation for nonorthogonal problems. *Technometrics* **12**, 55–67 (1970).

52. Künzel, S. R., Sekhon, J. S., Bickel, P. J. & Yu, B. Metalearners for estimating heterogeneous treatment effects using machine learning. *Proc. Natl Acad. Sci. USA* **116**, 4156–4165 (2019).

53. Kennedy, E. H. Towards optimal doubly robust estimation of heterogeneous causal effects. *Electron. J. Stat.* **17**, 3008–3049 (2023).

54. Wager, S. & Athey, S. Estimation and inference of heterogeneous treatment effects using random forests. *J. Am. Stat. Assoc.* **113**, 1228–1242 (2018).

55. Tibshirani, R. Regression shrinkage and selection via the lasso. *J. R. Stat. Soc. B* **58**, 267–288 (1996).

56. Lipkovich, I., Dmitrienko, A. & D'Agostino, R. B. Sr. Tutorial in biostatistics: data-driven subgroup identification and analysis in clinical trials. *Stat. Med.* **36**, 136–196 (2017).

57. Agresti, A. & Caffo, B. Simple and effective confidence intervals for proportions and differences of proportions result from adding two successes and two failures. *Am. Stat.* **54**, 280–288 (2000).

58. Konstantopoulos, S. Fixed effects and variance components estimation in three-level meta-analysis. *Res. Synth. Methods* **2**, 61–76 (2011).

59. Pustejovsky, J. E. & Tipton, E. Small-sample methods for cluster-robust variance estimation and hypothesis testing in fixed effects models. *J. Bus. Econ. Stat.* **36**, 672–683 (2018).

60. DerSimonian, R. & Laird, N. Meta-analysis in clinical trials. *Control. Clin. Trials* **7**, 177–188 (1986).

61. Hartung, J. & Knapp, G. A refined method for the meta-analysis of controlled clinical trials with binary outcome. *Stat. Med.* **20**, 3875–3889 (2001).

62. Sidik, K. & Jonkman, J. N. A simple confidence interval for meta-analysis. *Stat. Med.* **21**, 3153–3159 (2002).

63. O'Hagan, A., Stevens, J. W. & Campbell, M. J. Assurance in clinical trial design. *Pharm. Stat.* **4**, 187–201 (2005).

64. Maurer, W. & Bretz, F. Memory and other properties of multiple test procedures generated by entangled graphs. *Stat. Med.* **32**, 1739–1753 (2013).

65. Bretz, F., Maurer, W., Brannath, W. & Posch, M. A graphical approach to sequentially rejective multiple test procedures. *Stat. Med.* **28**, 586–604 (2009).

66. Lin, W. Agnostic notes on regression adjustments to experimental data: reexamining Freedman's critique. *Ann. Appl. Stat.* **7**, 295–318 (2013).

67. European Medicines Agency. *Qualification Opinion for Prognostic Covariate Adjustment (PROCOVA)* (EMA, 2022).

68. US Food and Drug Administration. *Enrichment Strategies for Clinical Trials to Support Determination of Effectiveness of Human Drugs and Biological Products: Guidance for Industry* (FDA, 2019).

69. Grambsch, P. M. & Therneau, T. M. Proportional hazards tests and diagnostics based on weighted residuals. *Biometrika* **81**, 515–526 (1994).

70. Yardley, D. A. et al. TITAN: phase III study of doxorubicin/cyclophosphamide followed by ixabepilone or paclitaxel in early-stage triple-negative breast cancer. *Breast Cancer Res. Treat.* **164**, 649–658 (2017).

71. Wick, W. et al. Lomustine and bevacizumab in progressive glioblastoma. *N. Engl. J. Med.* **377**, 1954–1963 (2017).

72. Russell, W. E. et al. Abatacept for delay of type 1 diabetes progression in stage 1 relatives at risk: a randomized, double-masked, controlled trial. *Diabetes Care* **46**, 1005–1013 (2023).

73. Untch, M. et al. Lapatinib versus trastuzumab in combination with neoadjuvant anthracycline-taxane-based chemotherapy (GeparQuinto, GBG 44): a randomised phase 3 trial. *Lancet Oncol.* **13**, 135–144 (2012).

74. Piccart-Gebhart, M. et al. Adjuvant lapatinib and trastuzumab for early human epidermal growth factor receptor 2-positive breast cancer: results from the randomized phase III Adjuvant Lapatinib and/or Trastuzumab Treatment Optimization trial. *J. Clin. Oncol.* **34**, 1034–1042 (2016).

75. Hurvitz, S. A. et al. Neoadjuvant trastuzumab, pertuzumab, and chemotherapy versus trastuzumab emtansine plus pertuzumab in patients with HER2-positive breast cancer (KRISTINE): a randomised, open-label, multicentre, phase 3 trial. *Lancet Oncol.* **19**, 115–126 (2018).

76. Rini, B. I. et al. Atezolizumab plus bevacizumab versus sunitinib in patients with previously untreated metastatic renal cell carcinoma (IMmotion151): a multicentre, open-label, phase 3, randomised controlled trial. *Lancet* **393**, 2404–2415 (2019).

77. Ortega, H. G. et al. Mepolizumab treatment in patients with severe eosinophilic asthma. *N. Engl. J. Med.* **371**, 1198–1207 (2014).

78. von Minckwitz, G. et al. Trastuzumab emtansine for residual invasive HER2-positive breast cancer. *N. Engl. J. Med.* **380**, 617–628 (2019).

79. Schmid, P. et al. Pembrolizumab for early triple-negative breast cancer. *N. Engl. J. Med.* **382**, 810–821 (2020).

80. Herold, K. C. et al. An anti-CD3 antibody, teplizumab, in relatives at risk for type 1 diabetes. *N. Engl. J. Med.* **381**, 603–613 (2019).

81. Ramos, E. L. et al. Teplizumab and β-cell function in newly diagnosed type 1 diabetes. *N. Engl. J. Med.* **389**, 2151–2161 (2023).

82. Di Leo, A. et al. Results of the CONFIRM phase III trial comparing fulvestrant 250 mg with fulvestrant 500 mg in postmenopausal women with estrogen receptor-positive advanced breast cancer. *J. Clin. Oncol.* **28**, 4594–4600 (2010).

83. von Minckwitz, G. et al. Adjuvant pertuzumab and trastuzumab in early HER2-positive breast cancer. *N. Engl. J. Med.* **377**, 122–131 (2017).

84. Simpson, E. L. et al. Two phase 3 trials of dupilumab versus placebo in atopic dermatitis. *N. Engl. J. Med.* **375**, 2335–2348 (2016).

85. Chan, A. et al. Neratinib after trastuzumab-based adjuvant therapy in patients with HER2-positive breast cancer (ExteNET): a multicentre, randomised, double-blind, placebo-controlled, phase 3 trial. *Lancet Oncol.* **17**, 367–377 (2016).

86. Bear, H. D. et al. Sequential preoperative or postoperative docetaxel added to preoperative doxorubicin plus cyclophosphamide for operable breast cancer: National Surgical Adjuvant Breast and Bowel Project Protocol B-27. *J. Clin. Oncol.* **24**, 2019–2027 (2006).

87. Baselga, J. et al. Lapatinib with trastuzumab for HER2-positive early breast cancer (NeoALTTO): a randomised, open-label, multicentre, phase 3 trial. *Lancet* **379**, 633–640 (2012).

88. von Minckwitz, G. et al. Neoadjuvant chemotherapy and bevacizumab for HER2-negative breast cancer. *N. Engl. J. Med.* **366**, 299–309 (2012).

89. Cameron, D. et al. Adjuvant bevacizumab-containing therapy in triple-negative breast cancer (BEATRICE): primary results of a randomised, phase 3 trial. *Lancet Oncol.* **14**, 933–942 (2013).

90. Wen, P. Y. et al. Evaluation of regorafenib in newly diagnosed and recurrent glioblastoma: GBM AGILE phase II/III Bayesian randomized platform trial. *J. Clin. Oncol.* **44**, 1676–1686 (2026).

91. Saito, T. & Rehmsmeier, M. The precision-recall plot is more informative than the ROC plot when evaluating binary classifiers on imbalanced datasets. *PLoS ONE* **10**, e0118432 (2015).
